# Epiplexity for shrinkage and variable selection in clinical prediction models: a simulation and empirical study

**DOI:** 10.64898/2026.12.19.26370946

**Authors:** Willem M. Otte, Sem L. Kampman

## Abstract

**Background:** A small development sample provides limited information regarding how much to shrink coefficients in a prediction model. We asked whether prediction errors accumulated as the sample grows can guide shrinkage and variable selection. We tested whether models developed in small samples could be better calibrated and more accurate in new patients.

**Methods:** We chose the ridge penalty that minimised cumulative log-loss (prequential code length). For regression fitted to convergence, our estimate of epiplexity is predictive minimum description length regret. We simulated logistic and Cox models with 5–50 candidate predictors and studied block selection among 1000 or 5000 predictors. In six datasets we validated each model within the development population and in a separate (external) population.

**Results:** Across 48 core logistic scenarios, epiplexity ridge had lower excess log-loss than heuristic shrinkage, bootstrap shrinkage and Firth’s correction in every scenario. Compared with cross-validated ridge, loss was lower in 4 scenarios and higher in 12. Differences in 32 scenarios fell within Monte Carlo error (two standard errors of the simulated mean difference). At three events per predictor, median slopes ranged from 0.95 to 1.09, yet only 32% of individual fits had slopes of 0.9– 1.1, compared with 5% for maximum likelihood, 29% for cross-validated ridge and 38% for bootstrap shrinkage. With 250 patients, 1000 predictors and sparse effects, block selection gave higher loss than LASSO, ridge or principal components regression. In GUSTO-I, a trial of thrombolysis for acute myocardial infarction, median slopes at ten events per predictor ranged from 1.00 to 1.04 internally and from 0.89 to 1.21 across held-out regions.

**Conclusions:** Tuning ridge by code length offered little improvement over established tuning methods. Given the correct number of blocks, block selection had the lowest loss of the feasible methods with 500 patients, whereas with 100 patients it usually predicted the same risk for everyone. A median slope near 1 gave little assurance about calibration in any one small sample. In our simulations, the number of events per candidate predictor mattered more than the choice among established shrinkage methods. In three datasets, calibration varied more across populations than across methods. Investigators should therefore plan an adequate sample size and validate a model in the intended population.

**Key messages:**

- We asked whether the prediction errors a clinical prediction model makes as its development sample grows could guide ridge shrinkage and the selection of groups of predictors.
- With few events per candidate predictor, ridge tuned in this way had lower loss than uniform shrinkage or Firth’s correction. It offered little benefit over ridge tuned by cross-validation, AIC or marginal likelihood.
- At three events per candidate predictor the median calibration slope was close to 1. Only about one-third of the individual models had a slope between 0.9 and 1.1.
- The number of events mattered more than which established shrinkage method was used. In three of six datasets, calibration differed more between populations than between methods.

**Graphical abstract:** 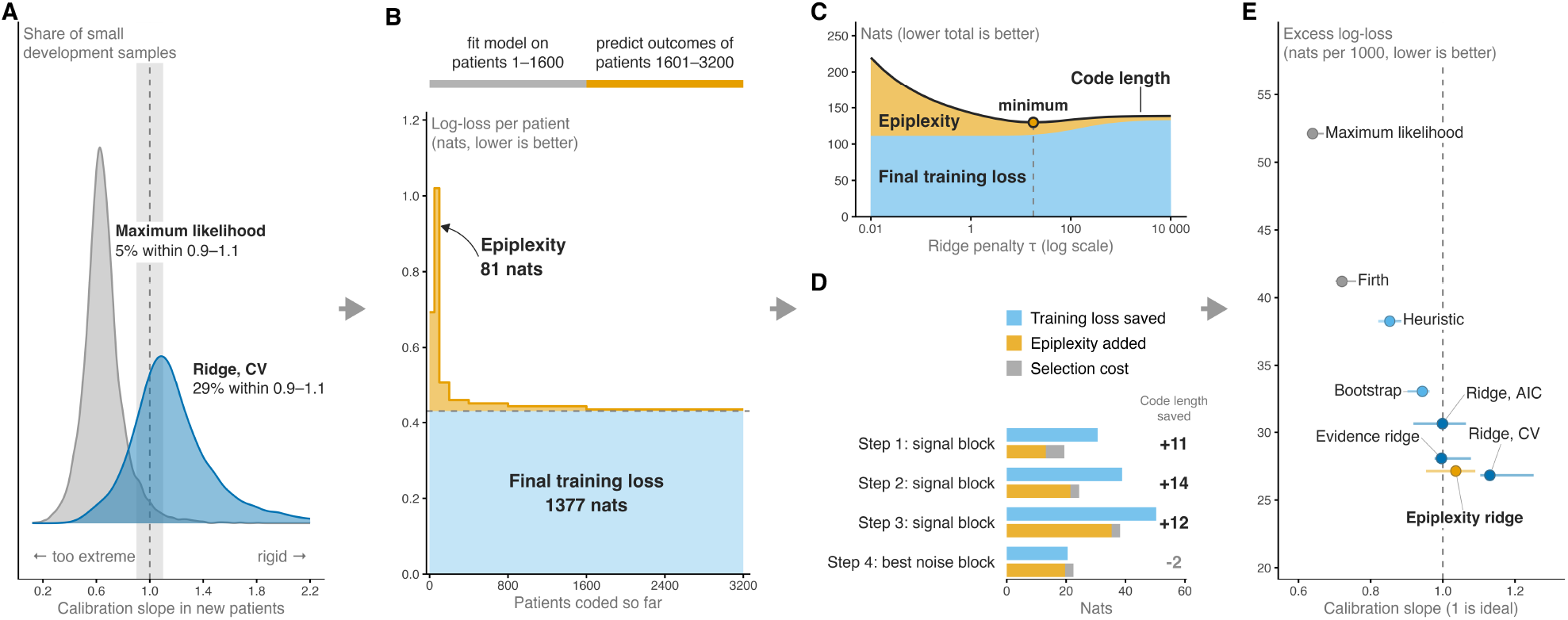

In a dataset with few events, a prediction model can assign risks that differ too widely between patients (i.e., that are too extreme). Shrinkage reduces these differences. However, it remains incompletely understood how much shrinkage should be applied to a model (and its coefficients) fitted to a single small sample. In this study, we used the errors (log-loss) that a model made as successive groups of patients entered the sample. Minimising their sum set the ridge penalty and selected groups of predictors. We tested in simulated and empirical datasets whether this improves calibration in new patients.

**(A)** At three events per candidate predictor, only 5% of maximum likelihood fits (grey) had a validation slope in the shaded interval of 0.9–1.1. Most slopes fell below 0.9. With ridge tuned by 10-fold cross-validation (blue), 29% fell in the interval and more than half exceeded 1.1. Each of the 12 scenarios contributed 500 development samples.

**(B)** We apply a logistic model with ten predictors to predict the outcome in 3200 simulated patients, added in successive batches. At each step we refit the model to all previous patients and predict the next batch. The strip above the curve shows the last step, in which a model fitted to the first 1600 patients predicts the other 1600. The total log-loss, or prequential code length, comprises both the final training loss (blue) and estimated epiplexity (orange).

**(C)** In one sample with ten predictors and five events per predictor, the weakest ridge penalty τ gives the largest estimate of epiplexity. We choose the value of τ that minimises total code length.

**(D)** Out of 20 blocks of 50 predictors, we simulate three to carry signal (i.e., to contain predictors that affect the outcome). A block is chosen to enter the model if the fall in training loss exceeds the sum of two increases. The first is the increase in estimated epiplexity, the extra loss incurred while the coefficients are being learned. The second is the cost of selecting the block, a charge that grows with the number of blocks still available. The numbers beside the bars give the net reduction in code length in nats. In this example all three signal blocks enter. Adding even the most promising noise block would increase code length by 2 nats.

**(E)** At three events per predictor, the points and bars summarise the median calibration slopes across 12 scenarios against mean excess log-loss. The dashed line marks a slope of 1. Epiplexity ridge (E_ridge_) had a median slope close to 1 and a mean excess log-loss comparable to that of cross-validated ridge (27.1 and 26.8 nats per 1000 patients, respectively).

## Introduction

A patient who has been seizure-free may wish to stop taking anti-seizure medications, and thus ask how likely seizures are to recur if medication is discontinued.^1^ The risk of seizure recurrence has implications for quality of life and driving.^2,3^ For patients with persistent seizures, it can also influence decision-making regarding epilepsy surgery.^4^ A clinical prediction model uses the patient’s characteristics to estimate the risk of an outcome (such as seizure recurrence), and can help guide shared decision-making.^5^

Several models may be available for the same clinical question. Reviews identified 48 models for treatment outcomes in newly diagnosed epilepsy and 113 for outcomes after epilepsy surgery.^6,7^ In cardiovascular medicine, a registry listed 1083 models for 183 combinations of disease and outcome published between 1990 and 2015.^8^ One review alone identified 363 models for cardiovascular events in the general population.^9^

With few events per candidate predictor, a model can fit chance associations specific to the development sample.^10,11^ Small samples were common in studies of COVID-19^12^ and in machine learning clinical prediction studies.^13^ The ten events per variable (EPV)^14^ rule of thumb has given way to sample size calculations that account for outcome frequency, the number of parameters and anticipated performance.^11,15^ Guidelines recommend reporting this calculation before analysis.^11,16–18^ Of studies of binary outcomes published in one month in 2020, only 8% reported a calculation. Where reviewers could calculate a minimum, 73% fell short.^19^ Reviewers also judged many epilepsy models to be at high risk of bias using PROBAST.^6,7,20^

Even in the same population, a model usually performs better in the patients used to fit it than in new patients. This difference is called optimism.^10,21^ An overfitted model may predict the right average risk while overestimating risk for patients at high risk and underestimating it for those at low risk. Its calibration slope in new patients will then be below 1.^10,22,23^ Either error can put a patient on the wrong side of a treatment threshold.^23^ Both the selected predictors and the size of their coefficients affect the spread of predicted risks.^10^

Investigators often screen predictors univariably or select them from a multivariable model using *P* values or Akaike’s information criterion (AIC).^10,24^ In six medical journals, P < 0.05 was the criterion in 29% of prediction studies that selected predictors during multivariable modelling.^25^ Univariable tests were the most common approach in paediatric epilepsy models.^26^ The problems with this screening method have been recognised since the 1990s.^27^ Both approaches favour coefficients that happen to be large (‘testimation bias’),^10,24,28^ and another sample may yield a different set of predictors.^29,30^ Each candidate gives the model an opportunity to fit noise.^10,21^ Sample size calculations should therefore count all candidates.^11^ Clinical knowledge, and a sketch of the assumed causal relationships between variables, can help narrow the list in advance.^24^ Whether or not the list is narrowed, any data-driven selection should be repeated in bootstrap samples to show how stable it is and how optimistic the model is.^10^

In genetic and imaging studies, candidate predictors can outnumber patients.^31,32^ Most studies using resting-state functional connectivity to predict outcomes after epilepsy surgery used small samples and lacked external validation.^32^ Lists of genes that distinguish groups often overlap little across subsamples,^31,33^ and selecting genes before cross-validation can seriously underestimate prediction error.^34,35^ Principal components regression retains combinations of predictors that explain much of their variation. Those combinations may predict the outcome poorly.^36^ In three microarray studies with survival outcomes, ridge regression performed better.^37^ A further constraint arises when measurements are missing. Any imputation procedure must work for a single new patient with the measurements available at the time of prediction.^38,39^

Even with prespecified predictors, estimated coefficients may be too large. Shrinkage draws predicted risks towards the average.^10^ Penalised regression applies shrinkage during estimation.^28,40^ Ridge retains all predictors,^41,42^ whereas the least absolute shrinkage and selection operator (LASSO), elastic net and group LASSO can set coefficients to zero.^43–46^ Other approaches multiply maximum likelihood (ML) estimates by a heuristic^47,48^ or bootstrap factor,^10^ or use Firth’s bias correction during fitting.^49^ Cross-validation (CV), information criteria and the bootstrap can guide the choice of penalty.^10^ The difficulty is that the penalty itself varies across small samples, as do the calibration slope and the risk predicted for a given patient.^30,50^ An average improvement in calibration across simulations^51–53^ offers limited guidance to an investigator with just one sample. Overall, a small sample holds limited information about which predictors to keep and how strongly to shrink them, and established methods can provide an unsuitable answer in any one sample. These observations motivated us to study a criterion that uses the prediction errors made at every stage of the growing sample.

### Epiplexity and the learning curve

Finzi et al. used a learning curve to estimate how much structure a procedure with limited computation can extract from data. They called this quantity ‘epiplexity’.^54^ Even a simple algorithm can generate a sequence that looks random to a learner with too little time to predict it. Finzi et al. call the residual unpredictability time-bounded entropy.^54^ In our application the learner includes every fitting decision, including predictor selection and tuning. For regression fitted to convergence the computational limit does not bind. Our estimate of epiplexity then reduces to predictive minimum description length (MDL) regret.

Consider a patient whose predicted risk is 1%. If the event occurs, the model incurs a log-loss of −log(0.01) = 4.6 and a Brier loss of (1 − 0.01)² = 0.98, where log is the natural logarithm. To construct the learning curve, we randomly order patients and divide them into groups, which we call batches. We fit a model to the first batch and predict outcomes in the next. We then add those patients to the training sample and repeat (Figure 1).^54^ Training samples range from a small fraction of the data to almost the full sample. In ordinary *K*-fold CV they are all of similar size. We score each prediction by the negative natural logarithm of the probability assigned to the observed outcome.^55^ Previous studies have used learning curves to assess whether enough observations were available for model development.^56^

**Figure 1.**
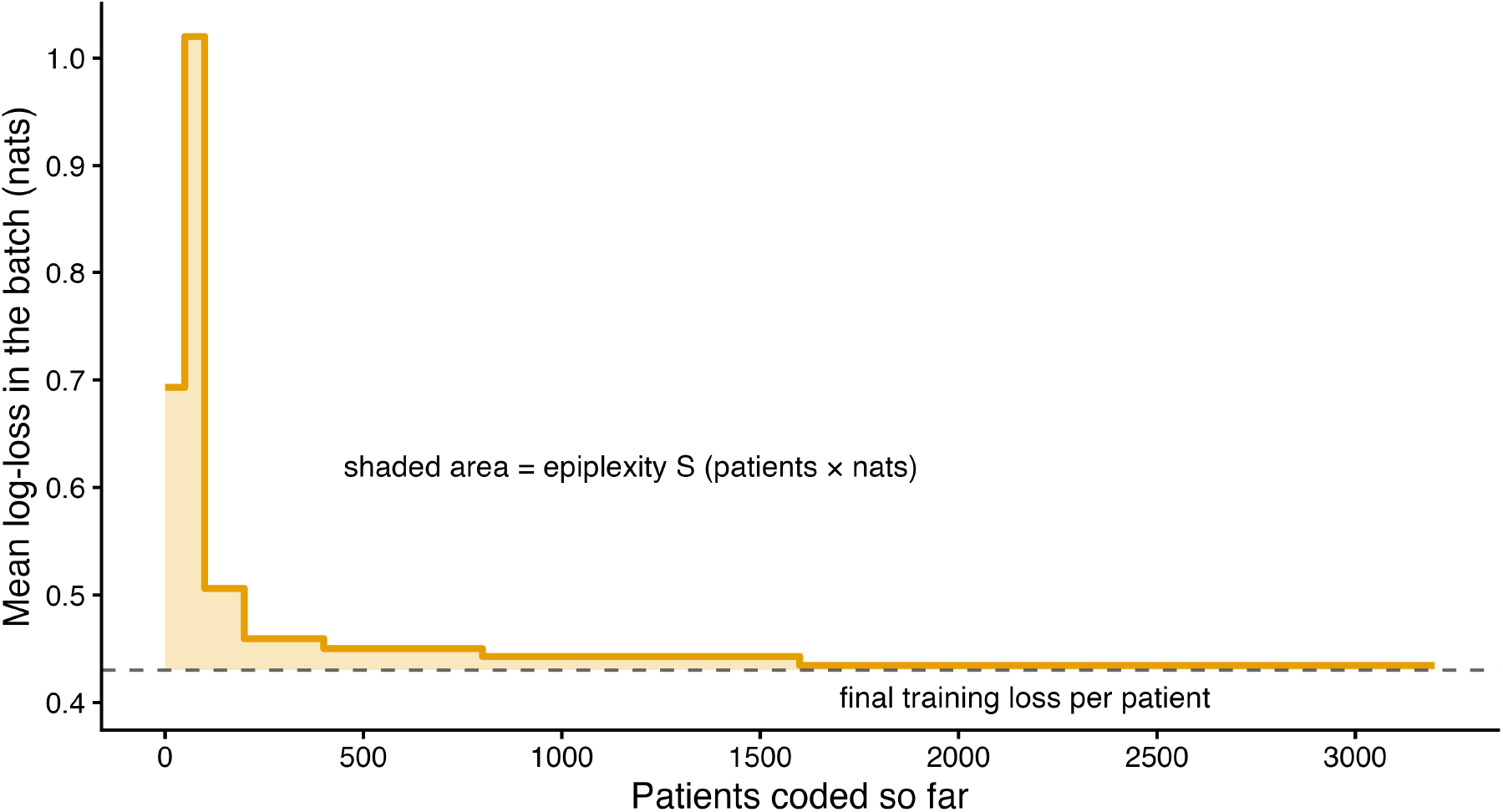
Loss in predicting the next batch of patients from a logistic model fitted by maximum likelihood to the preceding patients. There were 3200 simulated patients and 10 independent predictors, all with equal coefficients, and the mean risk was 0.2. To show the initial behaviour clearly, this illustration uses a first batch of 50 patients and the mean over 50 random orderings. The procedure described below would use a first batch of 22 patients and five orderings. All patients in the first batch are assigned probability 0.5, contributing log 2 nats each. There are only about ten events to estimate ten coefficients, so predictions for the second batch are worse on average than 50% for all. The dashed line shows the loss per patient from the final model on the development data. The shaded region is the estimated epiplexity, 81 nats. The final training loss was 1377 nats in total.

We sum the losses incurred before each patient’s outcome enters the fit. Subtracting the training loss of the final model gives our estimate of epiplexity.^54^ This difference can be large if the early predictions were poor or if overfitting made the final training loss unusually small.^10^ Maximising the difference could favour an overfitted model. Maximising epiplexity is thus not the goal of shrinkage tuning or variable selection, and we minimise the cumulative prediction loss instead.

When computation is not the limiting factor,^54^ this criterion has a familiar interpretation in Dawid’s prequential approach^57^ and Rissanen’s predictive MDL.^58^ A logistic model assigns a probability to each observed outcome. For survival data, a piecewise-exponential model gives a full likelihood that accommodates censoring.^59^

The cumulative loss is the prequential code length.^57,58^ A model that assigns a higher probability to an outcome needs a shorter code to describe it.^60^ Finzi et al. estimated the final loss on held-out data.^54^ We use the development sample. The shaded area in Figure 1 resembles optimism, although it includes predictions from models fitted at many sample sizes.^10,21^ With sequential updating in a regular, correctly specified model with *p* parameters, expected regret grows approximately as (*p*/2) log *n*. Total loss grows roughly in proportion to *n*.^58,60^

Predictive MDL has long been used to choose penalties and predictors.^61,62^ A Bayesian version averages each prediction over the posterior distribution of the coefficients given earlier patients. The resulting code length equals the negative log marginal likelihood, also called the negative log evidence.^63^ It also has an interpretation as exhaustive cross-validation over training sample sizes.^64^ In smoothing models, likelihood criteria have sometimes yielded less variable penalties than generalised CV.^65,66^

The learning curve also suggests a way to estimate a uniform shrinkage factor. Under regularity conditions, twice the rate of increase of plug-in regret with log *n* estimates the degrees of freedom (df) of a correctly specified model^58^ or Takeuchi’s effective parameter count under misspecification.^67^ This estimate can enter the heuristic shrinkage formula.^48^ It might account for some of the cost of searching among predictors, which a count of retained coefficients omits.^68–70^

A choice specific to the learning curve is what to hold fixed as the sample grows. A constant total ridge penalty corresponds to a fixed prior precision.^36^ A constant penalty per patient, the scale used by glmnet,^71^ increases the total penalty with sample size. In a quadratic approximation for one parameter, we show why the second choice can lead to excessive shrinkage in the final model (Supplement, Section S2). We also examine why the heuristic factor^48^ based on epiplexity can shrink an already penalised fit too far, and how much of the cost of variable selection the estimated df capture.^68,70^

### Aims and hypotheses

This study had three aims. The first was to test whether choosing the penalty by code length improves calibration and loss when there are few events per candidate predictor. The second was to test whether code length can select useful groups of predictors when predictors outnumber patients. The third was to examine whether calibration within the development population carries over to other populations. For the first aim, we expected ridge tuned by code length on the precision scale to give calibration slopes closer to 1 and lower excess log-loss than ridge tuned by CV or AIC, heuristic or bootstrap shrinkage and Firth’s correction. We studied 5–50 candidate predictors and 3–20 events per candidate predictor.

For the second aim, we expected selection of correlated groups of predictors, which we call blocks, by predictive MDL^61,62^ to improve on group LASSO, LASSO, elastic net, ridge and principal components regression, including ridge tuned by code length on all predictors. We varied sample size from 100 to 500, with 250 as the primary comparison. We examined missingness of 10–50% and compared ranking by code length with univariable, variance-based and random rankings.

The third aim arises because a model may lose calibration when the population changes. In the GUSTO-I trial of thrombolysis for acute myocardial infarction, for example, we could fit a model for 30-day mortality in one group of regions, then validate it both in other patients from those regions and in a region left out entirely. We made paired comparisons of calibration and loss in six datasets. In five of these the unit of observation was the patient, and in the sixth it was the clinical trial.

## Methods

We used the learning curve to select the penalty for ridge or LASSO, to estimate a single shrinkage factor for all coefficients, and to decide which blocks of predictors to include. Evidence ridge was the Bayesian comparator for ridge tuned by code length. It selects the penalty by marginal likelihood.

The main text gives the methods and results needed to follow and interpret the comparisons. The Supplement is for readers who wish to check or repeat the work. It covers the coding of survival outcomes (Section S1), the derivations (S2 and S3), settings, further results and sensitivity analyses for the two simulation studies (S4 and S5), and the sources and analysis of the empirical datasets (S6).

As in Steyerberg,^10^ we considered shrinkage after fitting, shrinkage during fitting (penalisation), and penalisation combined with variable selection. As with the GUSTO-I study of patients with myocardial infarction (*n* = 40,830),^28^ we drew a large number of small development samples and tested each resulting model on other patients. The calibration slope reflects the spread of the predicted risks. The prediction loss also reflects discrimination, that is, the separation of patients with different outcomes.

### The learning curve and the prequential code length

Figure 1 illustrates sequential fitting of a logistic model to 3200 simulated patients. After 50 patients, predictions for the next batch were worse than predicting 50% for everyone. The losses from all batches, these early ones included, add up to the total prediction loss. The final model uses all 3200 patients.

Suppose patient *i* has predictors *x_i_* and outcome *y_i_*. Then the log-loss is *ℓ_i_*(*θ*) = −log *p*(*y_i_* ∣ *x_i_*, *θ*), where *θ* comprises an intercept (or baseline hazard) and regression coefficients *β*. Losses are expressed in nats, from the natural logarithm. Successive fits are made at sample sizes *n*_0_ = *m*_0_ < *m*_1_ < ⋯ < *m_J_* = *n*, doubling each time if possible. Let *θ̂_m_* be the estimates after *m* patients. For a binary outcome, the prequential code length *L*, the final training loss *H* and the estimated epiplexity *S* are:

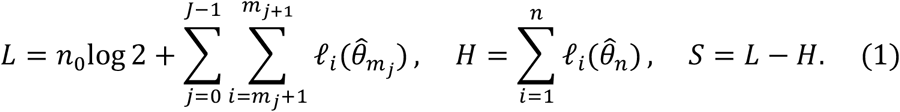

‘Prequential’ is a combination of ‘predictive’ and ‘sequential’.^57,60^ All patients after the first batch are predicted before they are used in fitting, and these predictions count towards *L*. The same patients count towards *H* through their loss under the final fitted model. *S* is thus an estimate of the total extra loss incurred by having to learn the coefficients. As there are no earlier patients to learn from, all methods assign probability 0.5 to each binary outcome in the first batch, contributing log 2 nats per patient. For survival outcomes, all methods contribute zero to *L* from the first batch (Supplement, Section S1).

We calculated code length for each fitting procedure in five steps.

1. Randomise the order of patients, to avoid confounding increasing sample size with changes in the population over time.

2. Let the first batch be *n*_0_ = max{20, 2(*p* + 1)} patients, where *p* is the number of candidate predictors, or max{20, ⌈*n*/8⌉} if the former exceeds a quarter of the sample. Score it as above.

3. Fit the model, with any selection and tuning, to the first *m*_j_ patients. Predict the patients that follow, up to *m*_j+1_ = 2*m*_j_, or all remaining patients if fewer. Repeat until all patients are scored. If the final batch is less than half the preceding one, pool them. Sum the losses over all batches to obtain *L*.

4. Fit the model to all *n* patients to obtain *H*. Set *S* = *L* − *H*.

5. Repeat steps 1–4 over *K* = 5 random orderings of the patients, with the same orderings for all methods. Average *L* and *S* over the orderings.

Procedures based on the learning curve are denoted *E*, with a subscript for their application. *E_ridge_* and *E_LASSO_* select the penalty, *E_s_*_ℎ*rink*_ estimates a single shrinkage factor to apply to all coefficients and *E_block_* selects blocks of predictors.

Finzi et al. estimated the time-bounded entropy, that is, the loss due to the unpredictable part, using an independent sample, and scaled it to the size of a reference dataset.^54^ Here *H* is calculated from the final fit to all development data, so there is a different split of *L* into *S* and *H*. The choice of the amount of penalty, and of blocks, depends on *L* only. Only *E_s_*_ℎ*rink*_ depends on the split of *L*, since it requires the rate of increase of *S* with log sample size.

We need to calculate the loss for each individual from a model fitted to preceding individuals only. With the partial likelihood of the commonly used Cox model, each individual’s contribution also depends on others in the risk set who are seen later. This dependence is part of the partial likelihood itself and arises before any baseline hazard is estimated. We therefore used a piecewise-exponential model with constant baseline hazard in each of up to five intervals, which has a full likelihood and would be expected to give similar results to the Cox model if the true baseline hazard varies slowly within each interval.^59^ Individuals failing at time *t* contribute minus the log predicted density at *t*. Those censored at time *t* contribute minus the log predicted probability of surviving past *t*. The cut points and the weak prior on the baseline hazard were set for each fit using the training sample only (Supplement, Section S1).

### Choosing a penalty by code length (*E_ridge_* and *E_LASSO_*)

*E_ridge_* and *E_LASSO_* select the penalty applied to the regression coefficients. A number of values were tried, each yielding its own series of predictions along the learning curve. For ridge regression, the precision *τ* of the coefficients is specified, and so does not change with the number of patients. The glmnet package specifies a penalty *λ* per patient, so that the precision would increase in proportion to the number of patients if *λ* were held constant.

1. Try 25 penalties, equally spaced on a log scale. For ridge, subtract *τ*/2 ∑*_k_ β_k_*^2^ from the log-likelihood summed over all patients, with *τ* varying between 10^−2^ and 10^4^ for up to 100 predictors. For LASSO, subtract *τ* ∑*_k_* |*β_k_*|. The maximum value of *τ* is the smallest one that shrinks all coefficients to zero in the complete development sample, and the minimum is one thousandth of this value. The same set is tried at each sample size.

2. As in the steps above, find *L* for each value of the penalty, using the same orderings and the same batches.

3. Use the penalty with the smallest *L* to fit all patients.

The intercept and baseline hazard were unpenalised. All batches were included in calculating the loss, although there might be few or no events in the early ones. LASSO, and ridge with over 100 predictors, were computed with glmnet. Any failure of glmnet was taken, without warning, to be an intercept-only fit, including for the final fit to all data (Supplement, Section S1). If the maximum or minimum value tried was selected, this was noted and the range was not extended. There are approximately 25 × 5 × log_2_(*n*/*n*_0_) fits for *n* patients. The random orderings were generated with one fixed seed, and the sensitivity of the selected penalty to this was not investigated.

For ridge, *τ* corresponds to the precision (reciprocal variance) of a symmetric normal prior for each regression coefficient.^36^ The glmnet package places its penalty *λ* on the mean log-likelihood per patient. For fixed *λ*, then, *τ* = *mλ* increases linearly with the number of patients *m* in the current fit.^71^

If the loss is approximately quadratic near its minimum, the prior precision minimising expected loss for future patients does not depend on the sample size, for one coefficient.^41^ We extended this result to each stage of the learning curve (Supplement, Section S2). If expressed as a precision, the optimal penalty should be the same for each batch and for the final fit. If it is expressed as a penalty per patient, the initial fits require a larger value. Accumulation of losses over the initial batches may then result in too large a penalty being selected, and so a calibration slope above 1 on validation. The approximation by a quadratic may be poor with small numbers of events, or if the appropriate penalties differ between coefficients. *E_ridge_* was calculated both ways.

Selecting the common prior precision to maximise the evidence, or marginal likelihood, is the corresponding Bayesian method, analogous to *E_ridge_*, and is called evidence ridge here. A Laplace approximation was used, from the mgcv package.^63,66^ Minus log evidence may be interpreted as the code length for predictions averaged over all coefficient values, in proportion to their plausibility given the earlier patients, and does not depend on the ordering of the patients.^64^ *E_ridge_* is an approximation to this, using one set of estimates for each batch.

### Epiplexity as a count of degrees of freedom (*E_shrink_*)

For uniform shrinkage, all coefficients other than the intercept are shrunk by the same factor and the intercept is re-estimated. If there was a fixed set of candidate predictors, a simple heuristic is *s* = (*χ*^2^ − df)/*χ*^2^,^48^ with df the number of candidate coefficients (excluding the intercept) and *χ*^2^ the likelihood-ratio statistic for the model, as described by Steyerberg.^10^ Provided the model is correctly specified and fitted by regular maximum likelihood, the expected regret of successive updates grows approximately as 1/2 df log *n*.^58^ For *E_s_*_ℎ*rink*_, df*_E_* is therefore taken as twice the slope of the epiplexity against log *n*, adjusted for the size of the batches and net of the same quantity for an intercept-only fit (Supplement, Section S3). Then *s_E_* = (*χ*^2^ − df*_E_*)/*χ*^2^, with negative values set to zero. Thus some of the cost of model selection is allowed for, provided that selection is repeated at each update.^68,70^ We wished df*_E_* to be within 10% on average of the df for the best multiplier, and imposed this requirement in each of 4 pilot scenarios before allowing *E_s_*_ℎ*rink*_ into the main comparison of calibration. This requirement was not met, so *E_s_*_ℎ*rink*_ serves only as a diagnostic, and the Supplement gives its results (Sections S3 and S6). We applied *E_s_*_ℎ*rink*_ only after ML, because a penalised fit may need a different correction (Section S2).

### Selecting blocks of predictors by code length (***E_block_***)

It might be desirable to admit a number of predictors together, such as a family of co-expressed genes.^46,72^ *E_block_* provides a check on whether prediction is improved enough to justify admitting a block of correlated predictors. The code length with all predictors of the blocks in set *A* included in the model is *L*(*A*). It is calculated as for *E_ridge_*, adding log 25 nats for the choice of one of 25 penalties. *L*(∅) is the code length of an intercept-only model, and *G* the total number of blocks.

1. Screen. Calculate *L*(∅) − *L*({*g*}) for each block *g* by itself, and retain those with the largest positive values, up to ten blocks.
2. Select. With no blocks in the model initially, calculate *L*(*A*) − *L*(*A* ∪ {*g*}) − log(*G* − |*A*|) for each block left after the screen. The last term is the cost of selecting one of the blocks still available. Admit the block with the largest positive value, and repeat until no other block has a positive value.
3. Fit. Apply *E_ridge_* to all predictors in the selected blocks, or fit an intercept-only model if none was selected.

So, with 20 blocks, the first one selected would need to decrease the code length by about 6 nats, to allow for the choice of block and of penalty. Later blocks would need to decrease the training loss sufficiently to allow for the additional epiplexity and for the choice among the remaining blocks. Selection of models by code length has been proposed before.^61,62^ We apply it to blocks of predictors, with the penalty selected by *E_ridge_*, and evaluate *E_block_* in the presence of missing data. There is no claim that this stopping rule is optimal.

### Overview of methods

All the methods in Table 1 ultimately reduce to a linear predictor and an intercept or baseline hazard, and may be validated in the same way. The predictors were standardised by their mean and standard deviation in the development sample, except in the first simulation study, where all had unit variance by construction. Only Firth’s method penalised the intercept. We switched off the internal standardisation of glmnet (standardize = FALSE), so that the penalty applied to the predictors on this scale.

**Table 1.** Methods compared, according to when shrinkage is applied. Sim 1, first simulation study, with 5–50 candidate predictors. Sim 2, second simulation study, with 1000 or 5000 candidates. Emp, empirical study. CV, cross-validation. AIC, Akaike’s information criterion. df, degrees of freedom. Effective df, trace of the information matrix times the covariance matrix for the penalised fit.^73^

| Method | How the amount of shrinkage is set | Used in |
|---|---|---|
| *No shrinkage* |  |  |
| Maximum likelihood | none | Sim 1, Emp |
| *After fitting: one factor for all coefficients* |  |  |
| Heuristic shrinkage | $\frac{\chi^2-df}{\chi^2}$, df of all candidates | Sim 1, Emp |
| Bootstrap shrinkage | mean calibration slope of 200 bootstrap refits | Sim 1, Emp |
| *E<sub>shrink</sub>*, epiplexity shrinkage | $\frac{\chi^2-df_E}{\chi^2}$, diagnostic only | Sim 1, Emp |
| *During fitting* |  |  |
| Firth’s correction | penalty without tuning, logistic models only | Sim 1, Emp |
| Ridge, CV | 10-fold CV of the deviance | all |
| Ridge, AIC | penalised AIC with effective df | Sim 1, Emp |
| Evidence ridge | marginal likelihood | Sim 1, Emp |
| *E<sub>ridge</sub>* | code length | all |
| *While selecting predictors* |  |  |
| LASSO, CV | 10-fold CV | all |
| Elastic net, CV | 10-fold CV, equal mix of the two penalties | all |
| *E<sub>LASSO</sub>* | code length | Sim 1, Emp |
| Group LASSO, CV | 10-fold CV, estimated blocks of predictors | Sim 2 |
| *E<sub>block</sub>*, block selection | code length per block, then *E<sub>ridge</sub>* | Sim 2 |
| *By reducing the predictors to components* |  |  |
| Principal components regression | number of components by 10-fold CV | Sim 2 |

Two established methods apply shrinkage after fitting, with one factor for all coefficients. The heuristic shrinkage factor was calculated with the df of all candidate predictors and truncated at 0.^47,48^ For bootstrap shrinkage, 200 samples were drawn with replacement and fully analysed. Each resulting model was used to predict the original dataset, and the calibration slope calculated. The shrinkage factor was the mean of these 200 slopes, truncated at 1.^10^ After shrinkage, the intercept (or baseline hazard) was re-estimated given the other coefficients, so that for a logistic model the average predicted probability equalled the proportion of events, as Steyerberg recommends.^10^ If ML failed to converge, as happens with complete separation,^74^ a small ridge penalty was applied (*τ* = 0.01) and this was noted.

Ridge and Firth’s correction apply shrinkage during fitting. The ridge penalty was chosen to give minimum cross-validated deviance with ten folds. With fewer than 20 events, or fewer than 20 patients in the smaller class, the number of folds was half the number of events or of patients in the smaller class, with a minimum of three.^42,71^ For Cox models, the cross-validated partial likelihood deviance was minimised.^75^ For AIC, 49 precisions were tried, from 10^−2^ to 10^4^, and the one that maximised the *χ*^2^ of the fitted model minus twice its effective df was chosen.^10,73^ Firth’s method increases the log-likelihood by half the log determinant of the information matrix. This corrects bias to first order, and there is no tuning parameter to choose.^49,74,76^ In the first simulation we also used a variant (FLIC) that re-estimates the intercept with the other coefficients held fixed, so that the average predicted risk is correct.^77^

Other methods apply shrinkage while selecting predictors, or reduce the predictors to components. For LASSO and elastic net, the penalty was chosen by cross-validation.^43,45,71^ The LASSO was fitted with the penalty giving least mean error and, in the first simulation and the empirical study, also with the greatest penalty whose mean error was within 1 standard error of this minimum.^36^ Two further methods were used in the second simulation only. Group LASSO chose whole groups of predictors.^46,78^ Principal components regression used 1, 2, 3, 5, 8, 13 or 20 components in place of the predictors, with the number chosen by cross-validation.^36^

For survival models based on partial likelihood, a piecewise-exponential baseline hazard was estimated afterwards with the linear predictor held fixed, so that they could be coded and validated like the others (Supplement, Section S1).

### First simulation study with 5–50 candidate predictors

Simulations were designed and reported according to the ADEMP structure (aims, data-generating mechanisms, estimands, methods and performance measures), as recommended by Morris et al.^79^ Principally, we wished to know if *E_ridge_* would give less excess log-loss and calibration slopes closer to 1 than its main competitors. These were ridge with the penalty chosen by CV or AIC, heuristic and bootstrap shrinkage, and Firth’s correction. We were also interested in *E_LASSO_* relative to cross-validated LASSO, and in whether *E_ridge_* would agree with evidence ridge, allowing for Monte Carlo error, measured by the Monte Carlo standard error (MCSE). Further, we wished to see how accurate df*_E_* was, and how far an individual patient’s predicted risk varied with the development sample.^30^

For the 48 core scenarios, the number of predictors was 5, 10, 20 or 50, the number of events per variable (EPV) was 3, 5, 10 or 20, and the true coefficients followed one of three patterns.^14,15^ All predictors had a standard normal distribution. Adjacent ones were correlated 0.3, and those *k* positions apart 0. 3*^k^*, so 0.09 with one in between. Coefficients were all the same, or declined geometrically, with the *k*th proportional to 0. 8*^k^*^−1^, or were all equal for the first 30% of predictors, rounded up, and zero for the remainder. They were then multiplied by a constant to give the true model a concordance of 0.8, and the intercept was chosen so that the mean risk was 0.2. The development sample size was therefore *n* = EPV ⋅ *p*/0.2, varying from 75 (5 predictors, EPV 3) to 5000 (50 predictors, EPV 20).

Most of the other seven groups of scenarios began with ten equal effects and 5 or 10 EPV (Supplement, Table S1). We then made the outcome rare or balanced, or the coefficients smaller, left some true terms out of the fitted model, or narrowed the case mix in the validation sample. Survival times were generated under a Cox model with a Weibull baseline hazard, and 30% or 60% were censored.^80^

For one group of scenarios, 6 of the 20 predictors had non-zero coefficients. For maximum likelihood and the shrinkage that follows it, predictors were dropped by backward elimination when *P* > 0.157, approximately the AIC cut-off for 1 df.^28^ The heuristic counted all 20, the bootstrap repeated the elimination in each resample, and *E_s_*_ℎ*rink*_ allowed for all 20. No predictors were eliminated before applying any penalised method. Scenarios with no true effects, with 5 true predictors and 15 others, and with 50 EPV were included as controls.

For each scenario 100,000 validation patients were generated. We wished to assess agreement of predicted with true risk, irrespective of the events that happen to occur in any particular set of patients. For binary endpoints the outcome was therefore set equal to each patient’s true risk. Fitting a logistic regression of this on the linear predictor gives a calibration slope, less than 1 if the predicted risks vary too much and greater than 1 if they vary too little.^10^ Fitting with the linear predictor as an offset gives calibration in the large.^22^ Excess log-loss was defined as the mean log-loss less that of the true model, in nats per patient, so it would be 0 only if every true risk were correctly predicted. We also computed the root mean square and mean absolute difference between predicted and true risk, and concordance. We wished to know how far each shrinkage factor was from its best value, defined as the calibration slope of the maximum likelihood fit in the validation data. We defined instability as the standard deviation, over development samples, of the predicted risk for one patient, averaged over 500 validation patients.^30^ For the Cox model, the slope came from a Cox regression of the uncensored validation times on the linear predictor, and the other measures were assessed at the median time to event (Supplement, Section S4).

The methods marked Sim 1 in Table 1 were all applied to each development sample, allowing paired comparisons. Firth’s correction was not used with the Cox model. The primary comparisons were of *E_ridge_* with heuristic and bootstrap shrinkage, ridge tuned by CV or by AIC, and Firth’s correction with and without re-estimation of the intercept. Whether *E_ridge_* agreed with evidence ridge, to within 2 MCSEs, was of secondary interest. The same holds for comparisons with all other methods, again as paired differences over the development samples.

The primary measures were mean excess log-loss (or, for the Cox model, the integrated Brier score up to the median event time) and the mean absolute deviation |*b* − 1| of the calibration slope *b* from 1. The MCSE of the mean difference between any two methods was estimated.^79^ With the number of replicates used, differences of less than 2 MCSEs could not be told apart from zero.

There were 500 replicates for each core scenario and 250 for all others. At 3 and 5 EPV a few fits gave nearly the same risk to every patient, and their slopes could be extreme. Mean slopes should thus be interpreted cautiously, and medians and the proportion of slopes between 0.9 and 1.1 preferred. If all predictions for a sample are the same, the calibration slope is undefined, although the software returned finite slopes for some of these fits. We left them in the original summaries and investigated their influence post hoc for the 48 core logistic scenarios (Supplement, Section S4). All constant fits were included for the losses.

### Second simulation study with 1000 or 5000 predictors and missing values

We asked whether, with 250 observations and 1000 candidates, *E_block_* would result in less excess log-loss and a calibration slope nearer 1 than group LASSO, LASSO, elastic net, ridge and principal components regression over all candidates, and *E_ridge_* over all candidates. Further questions were the effects of varying the sample size, number of candidates, distribution of non-zero coefficients and amount of missing data. We also asked what value, if any, the ordering of blocks provided by *E_block_* has in addition to the final fitted model. Lastly, we assessed the ability of *E_block_* to identify blocks containing non-zero coefficients and exclude others, particularly those showing large variation. Candidates were divided into independent groups or blocks of 50, so 1000 candidates comprised 20 blocks and 5000 comprised 100 blocks. All candidates within each block correlated equally, 0.5 in each of 3 blocks containing non-zero coefficients, 0.9 in 2 blocks with no non-zero coefficients. Predictors in these 2 blocks dominate the early principal components, as they vary together most strongly, and are referred to below as trap blocks for principal components regression.^36^ Correlation was 0.3 in all other blocks. For ‘sparse’ non-zero coefficients there were 5 equally-affected candidates per block. For ‘spread’, all 150 candidates in the three relevant blocks contributed. Coefficients were scaled to give a true concordance index of 0.80, and the intercept set to give an average risk of 0.3. Combinations with 100, 250 and 500 observations, 1000 and 5000 candidates, and each distribution of signal, defined 12 scenarios with complete data.

For 12 further scenarios with 250 patients and 1000 candidates, we kept one block complete. In the remaining blocks an average of 10%, 30% or 50% of values were missing. Values were missing either completely at random or at random conditional on the observed predictors, with the probability increasing as values in the complete block increased.^81^ We generated missing values in the same way for validation patients. Each of the two Cox scenarios, one per signal pattern, had 30% random censoring. One further scenario contained no signal. We used 200 replicates and 10,000 validation patients per scenario.

All steps were carried out using development observations only, to allow subsequent application either to one observation or all validation observations.^38,39^ Missing values were either replaced by the corresponding median in development observations, or estimated using 10 principal components, calculated over 20 cycles.^82^ For a new patient we fitted component scores to the observed measurements and predicted the missing values from those scores. All candidates were then standardised.

In each development sample, blocks were determined by partitioning the candidates into *p*/50 groups using k-means^83^, so that only the number of blocks was known in advance. All block methods except the oracle used these partitions. If medians were used for imputation, an extra candidate was included in each block, equal to the fraction of missing values for that block for each observation.^38^

We applied the Sim 2 methods listed in Table 1. With more than 100 retained predictors, *E_ridge_* used glmnet and 25 precisions ranging from 10^−1^ to 10^5^. To assess the importance of the order of selection we chose as many blocks as *E_block_* retained, ranking them by univariable association with the outcome, by variance or at random. We fitted *E_ridge_* to the resulting predictors and compared loss with *E_block_*. The oracle fitted *E_ridge_* to the three true signal blocks. We made paired comparisons as in the first simulation, using integrated Brier score to the median validation event time for Cox models. We counted retained predictors and blocks. For each method we also recorded the fraction of true signal blocks retained, the proportion of retained blocks without signal and the number of highly correlated noise blocks retained. A block counted as retained if any of its predictors had a non-zero coefficient. We went on to compare *E_block_* with all prespecified alternatives after a pilot in which it met our condition for lower loss than group LASSO (Supplement, Section S5).

### Empirical validation within and across populations

For GUSTO-I, small samples were taken leaving out one of the regions. Models for 30-day mortality were tested on the unused patients in the sampled regions (internal validation) and on the patients in the region left out (external validation). This extends previous work by Steyerberg et al. with the same data.^10,28^ All steps of model development were carried out separately for each development sample. Similar procedures were followed with the other datasets.

We wanted to see if *E_ridge_* would have calibration slopes close to 1, and lower log-loss (or Brier score for survival outcomes), than its comparators with 5, 10 or 20 events per candidate df. The comparators were heuristic and bootstrap shrinkage, ridge with the penalty chosen by CV and AIC, evidence ridge, LASSO and elastic net. All other methods, including Firth’s correction, were compared with *E_ridge_* in the same paired way. We also wished to know if good performance internally would extend to external validation, and if *E_s_*_ℎ*rink*_ would behave as in the simulations.

Details of the six datasets are given in Table 2.^84–93^ For GUSTO-I we used the eight binary predictors analysed by Steyerberg.^10^ They are shock, age over 65, anterior or previous infarction, diabetes, hypotension, tachycardia, more than one hour to relief of chest pain, and female sex. With TrialBench, trials registered in different periods could be compared. Each trial formed one observation, and the outcome was whether any death was reported. As planned enrolment was not available, we used the number actually recruited, which only becomes known when the trial is complete. The accuracy of predictions at registration may therefore be overestimated.

**Table 2.** Datasets of the empirical study. The events column gives the number of patients (or trials) in the smaller outcome class for logistic models, and the number of events for Cox models. df, total degrees of freedom of the candidate predictors (a categorical predictor with *k* levels contributes *k* − 1). In IST and UCI Heart the smaller class is formed by the patients without the outcome. Each unit with at least 100 events and 100 non-events was used in turn for external validation.

| Dataset | Outcome | Model | Size | Events | df | Split unit (held out) |
|---|---|---|---|---|---|---|
| GUSTO-I | death within 30 days | logistic | 40,830 | 2851 | 8 | region (14 of 16) |
| IST | death or dependency at 6 months | logistic | 18,304 | 6769 | 24 | country (15 of 36) |
| UCI Heart | coronary disease at angiography | logistic | 766 | 375 | 12 | centre (2 of 4) |
| Rotterdam and GBSG | recurrence or death within 5 years | Cox | 3668 | 1560 | 9 | cohort (2 of 2) |
| NWTS | relapse within 5 years | Cox | 4028 | 565 | 5 | study (2 of 2) |
| TrialBench | any death reported in a trial | logistic | 17,916 | 7020 | 26 | registration period (5 of 6) |

Observations from one region, country, centre, cohort, study or trial registration period were omitted (held out) in turn, and 100 random samples were taken from the rest, for each omitted unit and each EPV. The sample size was *n* = ⌈EPV ⋅ df/*r*⌉, where *r* was the proportion with the less frequent outcome, or with events, as appropriate, in the remaining observations. The omitted unit had to contain at least 100 events and 100 other outcomes,^94^ and no more than half of the remaining observations were included in any one sample. There were thus 115 combinations of dataset, omitted unit and EPV. Only samples with EPV 5 could be taken for UCI Heart, and EPV 20 was not achievable when the remaining observations were those of GBSG.

The unused observations from the development units made up the internal validation sample, and all observations from the omitted unit the external validation sample. For survival outcomes, follow-up was censored at five years throughout. All methods marked Emp in Table 1, and an intercept-only model, were fitted to each development sample. A small ridge penalty was used if ML failed to converge, as in the first simulation. This also affected the shrinkage after fitting, most markedly for IST.

For logistic models we calculated the calibration slope, calibration in the large, concordance, log-loss and Brier score.^10,22^ For survival outcomes the slope came from a Cox model with only the linear predictor. We also calculated the ratio of observed to expected five-year risk, concordance according to Harrell^21^ and Uno,^95^ and the five-year Brier score allowing for censoring.^96^

For each split, EPV level and type of validation, we calculated the median slope, the proportion of slopes between 0.9 and 1.1, and the mean losses, with their MCSEs.^79^ For each development sample we calculated the difference between *E_ridge_* and each other method in |*b* − 1| and in log-loss or five-year Brier score. We averaged these over samples for each omitted unit, and took the unweighted mean over the units. The criterion of two MCSEs therefore applies only to sampling variability in drawing development samples from these particular data. Other populations bring further uncertainty.

When no predictors are selected there is no calibration slope, and the number of such fits is shown for each method. Restricting the comparison to samples with a slope for both methods would favour methods that tend not to select predictors, as their worst results would be excluded. All constant predictions were included for losses. We also show results separately for each omitted unit, to give some indication of the range of performance on external validation.^90^ As a negative control, the outcome was randomly permuted once for each dataset and one unit analysed, at EPV 10 or the highest level possible. No method should then outperform the intercept-only model.

As a few Cox models gave slopes over 100 on external validation at 5 EPV, we also calculated the median of the paired differences in |*b* − 1| for each unit, although this was not planned in advance (Supplement, Section S6).

### Software

Gemini (Google) and Claude (Anthropic) were used for brainstorming, text condensation and proof validation. All analyses were performed in R.^97^ Coefficients, effective df, chosen penalties and Brier scores were checked against the corresponding routines in glm, glmnet,^71^ rms,^98^ mgcv,^66^ logistf,^74^ survival^99^ and riskRegression.^100^ All code, and the data cards with information on licences, can be found in the project repository (https://github.com/wmotte/epiplexity_in_clinical_prediction_models).

## Results

For maximum likelihood, the mean excess log-loss decreased from 52 nats per 1000 patients with 3 events per predictor to 6 with 20 events per predictor. Other differences in mean loss shown below are also per 1000 patients.

Brier scores, integrated Brier scores and differences in loss from the empirical study are likewise multiplied by 1000. Negative values indicate better performance for *E_ridge_* (*E_block_* where blocks were selected). Differences were considered detectable if greater than 2 MCSEs in magnitude. We did not specify in advance any difference below which two methods would be considered equivalent.

### Shrinkage with few events per candidate predictor

The results for calibration varied with the method being compared (Table 4). In the original calculations, *E_ridge_* had a smaller mean absolute deviation of the slope from 1 than cross-validated ridge in 44 of 48 scenarios. However, bootstrap shrinkage had a smaller deviation than *E_ridge_* in 33. *E_ridge_* had less excess log-loss than each of the two uniform shrinkage methods and each version of Firth’s correction in all 48 scenarios, and than AIC-tuned ridge in 38. Cross-validated ridge had more loss than *E_ridge_* in only four scenarios, and less in 12. So no method was best on both calibration and loss.

The greatest reductions in excess log-loss due to shrinkage occurred at 3 and 5 events per candidate predictor (EPV). For 3 EPV, the mean excess log-loss per 1000 patients was 52 for maximum likelihood and 27 for *E_ridge_*, with intermediate values for Firth’s correction and the two uniform shrinkage methods (Table 3). In the 12 scenarios at that level, *E_ridge_* had 8 to 18 less excess loss per 1000 than heuristic shrinkage, 4 to 7 less than bootstrap shrinkage, and 10 to 16 less than Firth’s correction. With 20 EPV, these differences were all under 1 per 1000 (Figure 3).

**Table 3.** Calibration and excess log-loss by events per candidate predictor (EPV). There are 12 scenarios at each EPV level (four predictor counts × three effect patterns), each with 500 development samples. The ranges are of the scenario medians of the calibration slope, calculated against the true risks of 100,000 validation patients. Slopes below 1 mean that the predicted risks vary too much, and slopes above 1 that they vary too little. The percentage of slopes in 0.9–1.1 and the excess log-loss (nats per 1000 patients) are means over scenarios. The best uniform factor is the calibration slope of the ML fit in the validation sample, and so requires the validation outcomes. FLIC (very similar to Firth’s correction), the one-standard-error LASSO and the variants of *E_s_*_ℎ*rink*_ have been left out. Bold type indicates the best result, other than the validation benchmark. For ranges this is judged by the extreme further from 1. Some differences are within 2 MCSEs. The slopes are from the original calculations, and so include the numerical values returned for constant fits. The sensitivity analysis is in the Supplement, Section S4.

|  | Median slope |  |  |  | In 0.9–1.1 (%) |  | Excess log-loss |  |  |  |
| Method | EPV 3 | 5 | 10 | 20 | 3 | 20 | 3 | 5 | 10 | 20 |
|---|---|---|---|---|---|---|---|---|---|---|
| Maximum likelihood | 0.62–0.67 | 0.76–0.80 | 0.87–0.89 | 0.93–0.94 | 5 | 70 | 52.1 | 26.7 | 12.0 | 5.7 |
| Firth | 0.70–0.78 | 0.81–0.87 | 0.90–0.93 | 0.95–0.96 | 10 | 75 | 41.2 | 23.5 | 11.3 | 5.5 |
| Heuristic shrinkage | 0.82–0.92 | 0.90–0.98 | 0.96–0.98 | 0.98–0.99 | 23 | 79 | 38.3 | 22.0 | 10.9 | 5.4 |
| Bootstrap shrinkage | 0.90–0.96 | 0.94–0.99 | 0.97–0.99 | 0.98–1.00 | **38** | **80** | 33.0 | 20.7 | 10.6 | 5.4 |
| Ridge, CV | 1.10–1.25 | 1.10–1.19 | 1.06–1.10 | 1.04–1.07 | 29 | 72 | **26.8** | **17.5** | **9.5** | 5.0 |
| Ridge, AIC | **0.92–1.06** | 0.97–1.07 | 0.99–1.03 | 0.99–1.02 | 32 | 77 | 30.6 | 18.5 | 9.7 | 5.1 |
| Evidence ridge | **0.98–1.08** | **0.98–1.05** | **1.00–1.02** | **1.00–1.01** | 37 | 79 | 28.1 | 17.8 | 9.6 | 5.1 |
| LASSO, CV | 0.90–1.13 | 0.92–1.12 | 0.94–1.10 | 0.96–1.10 | 32 | 69 | 31.2 | 19.2 | 9.6 | **4.8** |
| Elastic net, CV | 0.93–1.17 | 0.95–1.15 | 0.96–1.11 | 0.98–1.10 | 31 | 68 | 29.1 | 18.2 | **9.5** | **4.8** |
| *E<sub>LASSO</sub>* | 0.87–0.97 | 0.92–0.99 | 0.95–0.99 | 0.98–1.00 | 34 | **80** | 31.5 | 19.3 | 9.8 | 5.0 |
| *E<sub>ridge</sub>* | 0.95–1.09 | 0.96–1.09 | 1.01–1.04 | 1.00–1.03 | 32 | **80** | 27.1 | 17.6 | **9.5** | 5.0 |
| *E<sub>ridge</sub>*, per-patient scale | 1.42–1.69 | 1.43–1.61 | 1.32–1.53 | 1.26–1.36 | 6 | 4 | 31.4 | 22.9 | 14.3 | 8.7 |
| Best uniform factor | 1.00 | 1.00 | 1.00 | 1.00 | 100 | 100 | 28.6 | 18.3 | 9.6 | 4.9 |

**Table 4.** Paired comparisons of *E_ridge_* with other methods over the 48 core scenarios. For each measure, the entries are the numbers of scenarios in which *E_ridge_* was better, not detectably different, and worse than the comparator, in that order. For excess log-loss and mean |*b* − 1| the cut-off was twice the MCSE of the mean paired difference. For median |*b* − 1| it was twice the bootstrap standard error of the median paired difference, based on 200 resamples. Here |*b* − 1| is the distance of the calibration slope from 1. An asterisk denotes a primary comparator. FLIC is Firth’s correction with the intercept re-estimated. All results are from the original calculations. Omitting constant fits changed four rows, in the middle column only (Supplement, Table S2).

|  | Excess log-loss | \|*b* − 1\| |  |
| Comparator | mean | mean | median |
|---|---|---|---|
| Maximum likelihood | 48 / 0 / 0 | 35 / 11 / 2 | 48 / 0 / 0 |
| Firth<sup>*</sup> | 48 / 0 / 0 | 28 / 11 / 9 | 46 / 2 / 0 |
| FLIC<sup>*</sup> | 48 / 0 / 0 | 28 / 11 / 9 | 45 / 3 / 0 |
| Heuristic shrinkage<sup>*</sup> | 48 / 0 / 0 | 21 / 19 / 8 | 29 / 18 / 1 |
| Bootstrap shrinkage<sup>*</sup> | 48 / 0 / 0 | 7 / 8 / 33 | 8 / 17 / 23 |
| Ridge, CV<sup>*</sup> | 4 / 32 / 12 | 44 / 3 / 1 | 46 / 2 / 0 |
| Ridge, AIC<sup>*</sup> | 38 / 5 / 5 | 31 / 11 / 6 | 4 / 43 / 1 |
| Evidence ridge | 37 / 7 / 4 | 11 / 11 / 26 | 11 / 14 / 23 |
| LASSO, CV | 24 / 3 / 21 | 26 / 10 / 12 | 26 / 21 / 1 |
| Elastic net, CV | 24 / 1 / 23 | 26 / 10 / 12 | 27 / 10 / 11 |
| *E<sub>LASSO</sub>* | 25 / 1 / 22 | 9 / 14 / 25 | 16 / 24 / 8 |
| *E<sub>ridge</sub>*, per-patient scale | 47 / 1 / 0 | 45 / 3 / 0 | 48 / 0 / 0 |

Differences in loss between the various ways of choosing the ridge penalty were usually small. Over all 48 scenarios, the median advantage of *E_ridge_* was 0.28 per 1000 over ridge tuned by AIC and 0.11 over evidence ridge, with maximum differences of 12.1 and 5.2. For 32 of 48, the difference from cross-validation was undetectable. Cross-validation had the lower loss in 12 scenarios, 10 of them with 50 predictors, by 0.04–0.65 per 1000. All 17 methods, including all *E_s_*_ℎ*rink*_ and LASSO variants, were ranked for each scenario. Overall, cross-validated ridge ranked best, with a mean position of 2.9, followed by *E_ridge_* at 3.4. For reference, Table 3 shows the result if all coefficients of the maximum likelihood fit were shrunk by the single best factor, that is, its slope in the validation sample. *E_ridge_* was better than this in 28 scenarios and worse in 16, with no detectable difference in 4.

For EPV 3, the median slopes of *E_ridge_* were 0.95 to 1.09, depending on the scenario. Only 32% of individual samples had slopes between 0.9 and 1.1. With EPV 10 or more, median slopes were 1.00–1.04 (Table 3 and Figure 2). The ranges of median slopes were slightly narrower for evidence ridge. All median slopes for cross-validated ridge indicated over-shrinkage, at 1.10 to 1.25 at EPV 3 and 1.04–1.07 at EPV 20. Both heuristic and bootstrap shrinkage under-shrank when EPV was low. The median slope was little affected by Firth’s method, at 0.70–0.78 compared with 0.62–0.67 for maximum likelihood at EPV 3, although the excess loss was reduced from 52 to 41 per 1000.

**Figure 2.**
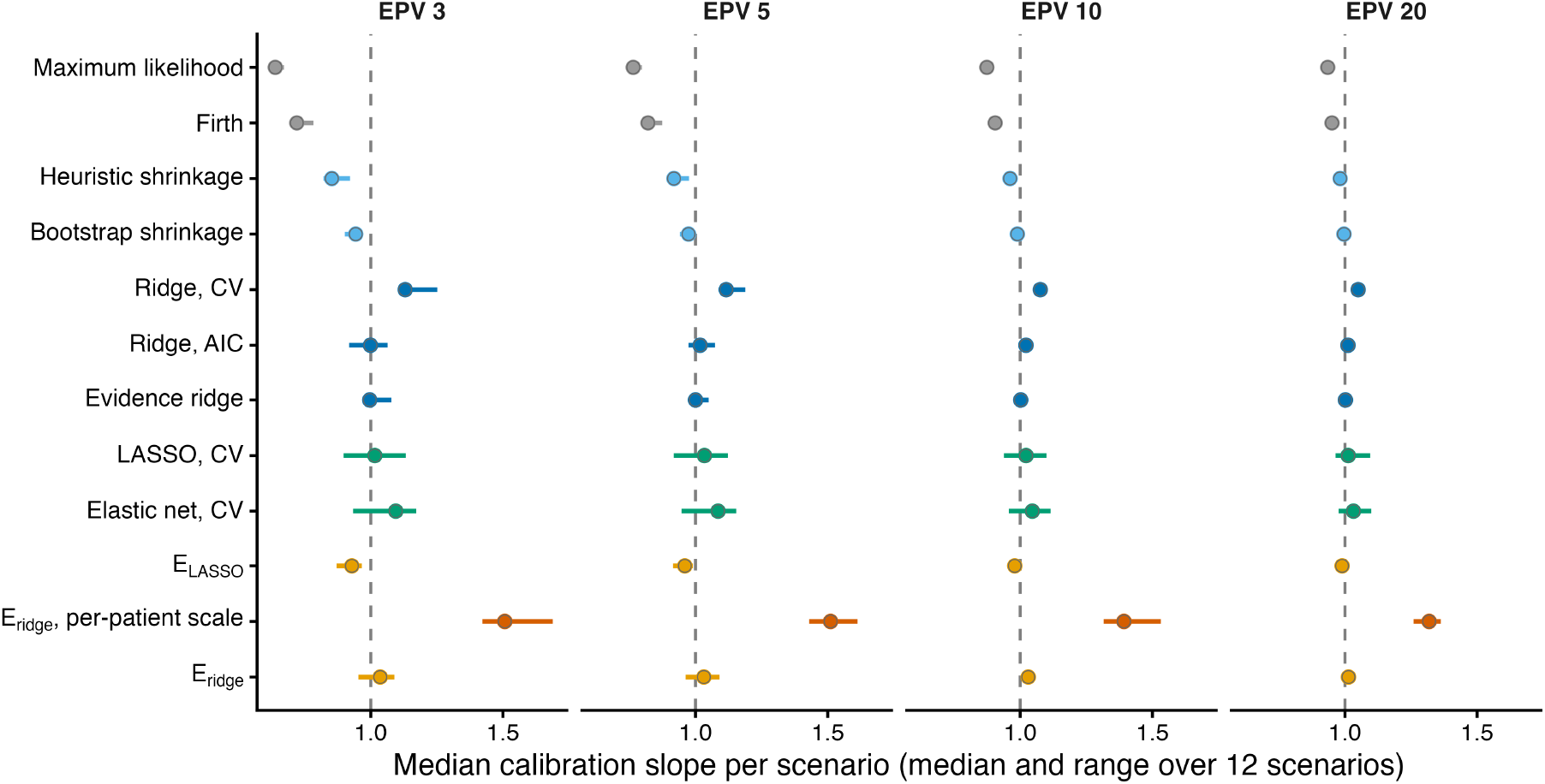
Calibration slopes in the core scenarios of the first simulation study. For each method and number of events per candidate predictor (EPV), the slopes from the 500 development samples were first summarised by their median in each scenario. The point is the median of these over the 12 scenarios and the line their range. The dashed line indicates a slope of 1. Maximum likelihood and Firth’s correction are shown in grey, and uniform shrinkage after fitting in light blue. Ridge tuned by cross-validation or AIC, and evidence ridge, are in dark blue. The LASSO and elastic net are in green, *E_ridge_* and *E_LASSO_* in orange, and *E_ridge_* on the per-patient scale in red. The fitted methods are those of Table 3.

**Figure 3.**
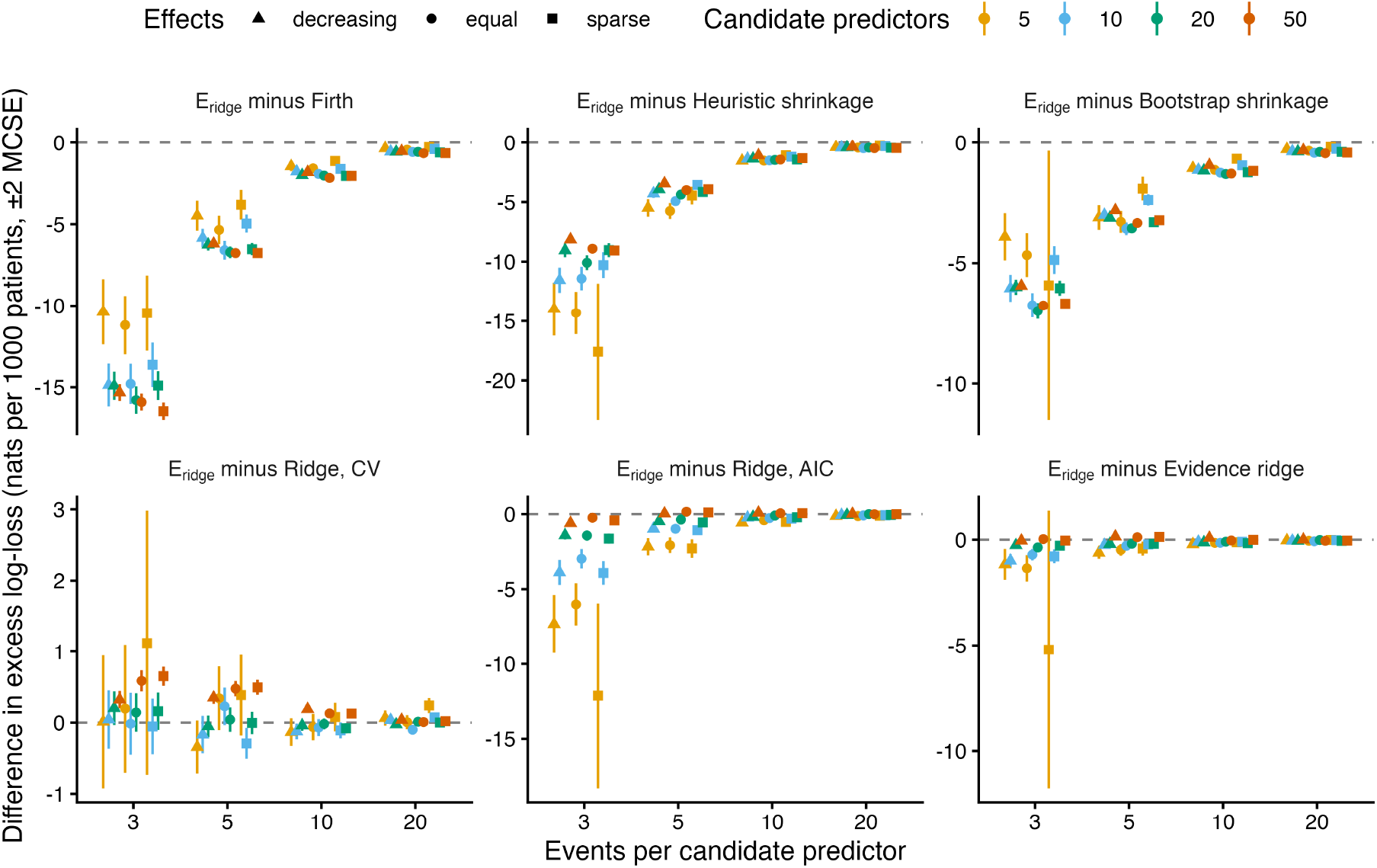
Differences in excess log-loss between *E_ridge_* and the primary comparators and evidence ridge, in the 48 core scenarios of the first simulation study. Points show means over 500 development samples, in nats per 1000 patients, with bars of ±2 MCSEs. Points below the dashed zero line indicate better performance of *E_ridge_*. Colours indicate the number of candidate predictors and symbols the pattern of effects. The vertical scales vary from panel to panel. Results for Firth’s correction with the intercept re-estimated are omitted, as they were nearly identical to those for Firth’s correction.

At 3 EPV, 38% of slopes from bootstrap shrinkage were between 0.9 and 1.1, compared with 37% for evidence ridge. *E_ridge_* chose the largest penalty available in 12 of 24,000 samples, all from the smallest development sets, with 75 patients, five predictors and 5–19 events (target 3 EPV). The predicted risks were then almost identical, and slopes reached about 3000. Slopes as high as 3000 and 400,000 were also obtained with AIC and evidence ridge, respectively. All bootstrap factors were 0.20 or greater and all the corresponding slopes were below 4. Leaving out constant fits changed the range of median slopes by no more than 0.01 for any method in Table 3 (Supplement, Section S4). None of the 6000 ridge fits tuned by code length was constant.

Since a few extreme slopes can dominate the mean absolute deviation, we also examined the median of the paired differences in |*b* − 1|, with twice its bootstrap standard error as the cut-off (Table 4). Against AIC-tuned ridge, 43 of 48 differences were within this margin. Four were in favour of *E_ridge_* and one in favour of AIC. Bootstrap shrinkage and evidence ridge each did better than *E_ridge_* in 23 scenarios, while *E_ridge_* was better than bootstrap shrinkage in eight and than evidence ridge in 11. *E_ridge_* had smaller deviations than cross-validated ridge in 46 scenarios and than Firth’s correction in 46. Excluding constant fits post hoc made no difference to any of the counts based on medians. For the mean deviation, counts changed slightly for four comparators (Supplement, Table S2).

With EPV 20, 77–80% of slopes were between 0.9 and 1.1 for *E_ridge_*, *E_LASSO_*, evidence ridge, AIC-tuned ridge, and heuristic and bootstrap shrinkage. The corresponding percentages were 68–72% for LASSO, elastic net and cross-validated ridge. Discrimination was almost the same for all methods. In the 12 scenarios with EPV 3, the concordance was 0.761 for maximum likelihood and the uniform shrinkage methods, since a positive uniform factor does not alter the order of the predicted risks. Cross-validated ridge, AIC-tuned ridge, evidence ridge and *E_ridge_* gave 0.771–0.773, and the true model 0.80.

Keeping the penalty per patient constant for all sample sizes led to over-shrinkage by *E_ridge_* in all scenarios, with median slopes of 1.26 to 1.69. The excess loss was increased by 1.4–6.8 per 1000 in 47 of 48 scenarios, in the direction expected from the approximation (Supplement, Section S2).

*E_LASSO_* had greater excess loss than the LASSO tuned for minimum mean error by cross-validation in 23 of 48 scenarios, less in 6, and was not detectably different in 19. Differences ranged from −0.9 to 1.5 per 1000. Slopes were closer to 1 for *E_LASSO_* in 31 scenarios. It had less excess loss and slopes closer to 1 than the LASSO with the largest penalty within one standard error in all scenarios. That rule over-shrank considerably, with median slopes up to 2.4.

The differences in loss between *E_ridge_* and evidence ridge were small (median 0.11 per 1000 in favour of *E_ridge_*), although larger than 2 MCSEs in most scenarios. *E_ridge_* had less excess loss in 37 scenarios. Evidence ridge had a smaller mean distance of the slope from 1 in 26 scenarios, and a smaller median paired distance in 23.

When all true effects were equal, *E_ridge_* had less excess loss than LASSO and elastic net in all 16 scenarios. With sparse effects, LASSO did better than *E_ridge_* in 14 of 16 scenarios, and elastic net in 15. When effects decreased steadily, *E_ridge_* was better than LASSO in 8 scenarios and worse in 7. Against elastic net it was better in 8 and worse in 8.

Uniform shrinkage estimated from the learning curve. *E_s_*_ℎ*rink*_ was unreliable in small samples. At 3 EPV it set all predictor coefficients to zero in 56.5% of samples, and the error in its shrinkage factor was larger than with the heuristic or bootstrap factor (Supplement, Section S3).

We took the standard deviation of the predicted risk for one patient over the development samples, averaged over 500 validation patients. At EPV 3 this was 7.1 percentage points for cross-validated ridge, 7.5 for *E_ridge_* and elastic net, 7.7 for evidence ridge and 8.0 for AIC-tuned ridge. It was 8.5 for bootstrap shrinkage, 9.3 for heuristic shrinkage, 10.1 for Firth’s method and 10.5 for maximum likelihood. More over-shrinkage resulted in smaller variation still. The values were 5.8 for LASSO with one standard error, 5.9 for *E_ridge_* with the penalty per patient, and 4.4 and 5.8 for two variants of *E_s_*_ℎ*rink*_. So a small value would be of little interest in itself, since it would be zero if every patient were assigned the same fixed risk in all samples. At EPV 20, values were similar for all methods in Table 3 (3.2–3.7), except 2.8 for *E_ridge_* with the penalty per patient.

Section S4 of the Supplement reports the variations and controls in full. *E_ridge_* generally gave lower loss than ML, Firth’s correction and uniform shrinkage wherever we fitted them, and differences among ridge methods were usually small. Backward selection made the greatest difference to the comparison with ML. With 6 true predictors out of 20, ML after backward elimination gave 2.9 per 1000 more loss than *E_ridge_* at EPV 5, and 0.7 per 1000 less at EPV 10. LASSO, elastic net and *E_LASSO_* gave 1.3–2.3 per 1000 less than *E_ridge_* at both EPVs. With no true effects, the loss was 3.1 per 1000 above that of the true model for *E_ridge_* and 25.2 for ML.

### Block selection with many candidate predictors

With 250 patients and 1000 candidate predictors, results depended on whether the signal was sparse or spread (Figure 4 and Table 5). With sparse signal, *E_block_* had an excess loss of 72 per 1000. All other primary comparators except group LASSO were lower, from 7 per 1000 lower for LASSO to 18 for principal components regression. With spread signal, the excess loss for *E_block_* was 39 per 1000. This was 14 and 9 per 1000 lower than LASSO and elastic net respectively, and not detectably different from either form of ridge or from principal components regression. Group LASSO performed worse than *E_block_* for both patterns, by 52 and 83 per 1000, and had a concordance of only 0.57–0.58. If *E_ridge_* was fitted to just the three blocks containing true signal, the excess loss was 33 per 1000 for sparse and 18 for spread signal.

**Figure 4.**
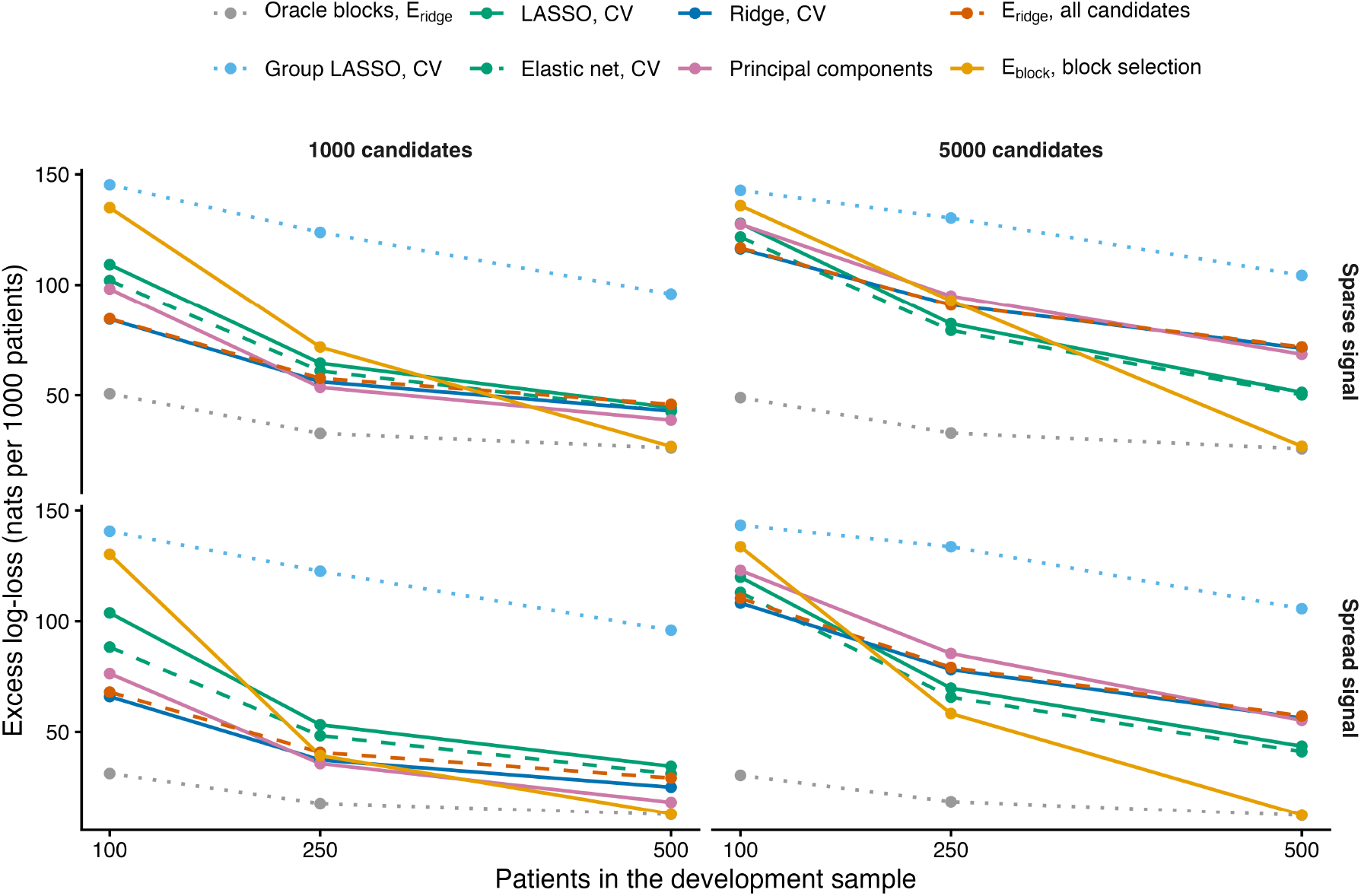
Excess log-loss in nats per 1000 patients, by sample size, for the 12 core scenarios of the second simulation study without missing values. Points are means over 200 development samples. The oracle fits *E_ridge_* to the three blocks with true signal, so it has information unavailable to any real method. It acts only as a benchmark and is not necessarily the best achievable result. *E_block_* selects blocks of predictors by code length and fits *E_ridge_* to them. With sparse signal, five predictors in each of the three blocks have an effect. With spread signal, all 150 predictors in the three blocks have a small effect.

**Table 5.** Second simulation study at 250 patients and 1000 candidate predictors, no missing values. Calibration, excess log-loss and discrimination are summarised over 200 development samples for each signal pattern. Slope is the median calibration slope among fits with an estimable slope. None is the percentage of samples with constant predictions. The programs did not distinguish an empty selection from an intercept-only model following failure of glmnet. Excess is the mean excess log-loss in nats per 1000 patients, and c is the mean concordance. The oracle fits *E_ridge_* to the three true signal blocks, which no real method can know. The best result in each column, leaving out the oracle, is in bold: the slope nearest 1, the lowest excess log-loss and the highest c.

|  | Sparse signal |  |  |  | Spread signal |  |  |  |
| Method | Slope | None (%) | Excess | c | Slope | None (%) | Excess | c |
|---|---|---|---|---|---|---|---|---|
| Oracle blocks, *E<sub>ridge</sub>* | 0.99 | 0 | 32.7 | 0.767 | 0.99 | 0 | 17.7 | 0.786 |
| Group LASSO, CV | 0.90 | 22 | 123.8 | 0.573 | 0.97 | 15 | 122.6 | 0.581 |
| LASSO, CV | 1.21 | 0.5 | 64.4 | 0.727 | 1.18 | 0 | 53.3 | 0.745 |
| Elastic net, CV | 1.29 | 0 | 60.9 | 0.735 | 1.25 | 0 | 48.4 | 0.752 |
| Ridge, CV | 1.15 | 0 | 56.1 | 0.739 | 1.17 | 0 | 37.4 | 0.763 |
| Principal components | 0.92 | 0 | **53.5** | **0.743** | 0.89 | 0 | **35.8** | **0.768** |
| *E<sub>ridge</sub>*, all candidates | **1.02** | 0 | 57.6 | 0.736 | **1.01** | 0 | 40.8 | 0.759 |
| *E<sub>block</sub>*, block selection | 0.88 | 21.5 | 71.7 | 0.684 | 0.93 | 5.5 | 39.4 | 0.749 |

For both patterns, *E_block_* had a smaller mean absolute deviation of the calibration slope from 1 than LASSO, elastic net, cross-validated ridge and group LASSO. This compares only models with non-constant predictions. It leaves out 43 of 200 *E_block_* fits with sparse signal and 11 of 200 with spread signal, and so favours *E_block_*. Among the remaining fits, LASSO, elastic net and cross-validated ridge tended to shrink too much (median slope 1.15–1.29), and *E_block_* too little (0.88) when the signal was sparse. The slopes for *E_ridge_* with all candidates were closest to 1 (1.01–1.02).

With 100 patients, 83–94% of samples gave constant predictions for *E_block_* (Figure 4). The excess loss of *E_block_* was 7–10 per 1000 lower than that of group LASSO, and higher than that of all other methods. Some of the constant fits may be due to failures of glmnet, which were not recorded. With 500 patients, a mean of 99% or more of the signal blocks were selected and very few noise blocks. In all four scenarios, loss for *E_block_* was then within 1.1 per 1000 of the oracle, and lower than for all other methods, by 12–44 per 1000 compared with cross-validated ridge and 18–31 compared with LASSO. With 250 patients and 5000 candidates, loss for *E_block_* was higher than for LASSO and elastic net when effects were sparse, and lower than for all other feasible methods when they were spread.

With 250 patients, 1000 candidates and 3 true blocks, *E_block_* selected on average 1.9 blocks if signal was sparse and 2.5 if spread. These included 62% and 82% respectively of the true blocks. No more than 0.5% of selected blocks contained no signal, and no more than 0.5% of samples included either of the 2 blocks containing highly correlated noise variables. About 20% of samples included 1 or more such variables with non-zero coefficient using LASSO. Ranking blocks by univariable association gave much the same loss as ranking by code length. Ranking by variance or at random increased it with 250 and 500 patients (Supplement, Section S5).

Allowing 10–50% missing values, with 250 patients and 1000 candidates, excess loss was greater for *E_block_* than cross-validated ridge in 17 out of 24 comparisons, with no detectable difference (all with spread signal) in the remainder. For *E_block_* it was greater than principal components regression in 20 out of 24 comparisons, and than *E_ridge_* with all candidates in 17. *E_block_*’s loss was less than LASSO in 12 comparisons and greater in 3. Low-rank imputation gave lower loss than median imputation in all 12 missing-data scenarios, a difference we did not test directly (Supplement, Section S5).

In both Cox scenarios (250 patients, 1000 candidate predictors), *E_block_* gave the lowest integrated Brier score of all feasible methods, by 3 to 44 per 1000. It was within 0.3 per 1000 of the oracle for the spread signal, and 0.6 for the sparse. With no true signal, *E_block_* selected a block in 1 of 200 samples. Its excess log-loss was 2.1 per 1000 relative to the constant true risk, compared with 3.5 to 7.4 for the six other methods. Selecting the same small number of blocks at random, or by variance, gave a similar result (1.9).

With 500 patients, the results for *E_block_* depend on the correct number of blocks being supplied to the clustering algorithm, which favours all the block methods. With fewer patients there were also constant predictions. Some of these may have been due to failures of glmnet, which are indistinguishable from empty models, and so it is difficult to attribute them all to the stopping rule of *E_block_*.

### Calibration within and across populations

A total of 11,500 development samples were drawn, 100 for each of the 115 combinations of dataset, held-out unit and EPV, and all were validated internally and externally. EPV here refers to the number of events per df of the candidate predictors (see Table 2). Maximum likelihood failed to converge for 92% of samples from IST, 20% from TrialBench, 13.5% from UCI Heart and 0.3% from GUSTO-I. In these cases a ridge model with a very small penalty was used. As a consequence, most of the maximum likelihood results on IST are affected, and so are the shrinkage factors derived from them. Refitting the baseline hazard after *E_shrink_* was unsuccessful for 0.7% of samples from NWTS, and 2.2% from Rotterdam and GBSG.

On internal validation, *E_ridge_* had lower loss than each of the 7 primary comparators for most combinations of dataset and EPV (Table 6). None of these 7 methods had lower loss than *E_ridge_* for more than 3 of the 16 combinations. Similarly, the slope of *E_ridge_* was more often closer to 1 than further from 1, with the exception of the comparison with evidence ridge. There, 10 combinations showed no detectable difference, while in 3 the slope of *E_ridge_* was closer to 1 and in 3 further away. Thus the hypothesis that *E_ridge_* would have lower loss and a better slope than all other methods was not supported.

**Table 6.** Empirical study. Paired comparisons of *E_ridge_* with each other method, for the 16 combinations of dataset and EPV level (10 for Firth’s correction, which was applied only to the logistic models). EPV refers to the number of events per candidate df. For each measure, the entries are the numbers of combinations for which *E_ridge_* was better than / not detectably different from / worse than the comparator. A difference counted as detectable if the paired difference, averaged over the held-out units, exceeded twice its MCSE. The loss measure was log-loss for the logistic models and the Brier score at 5 years for the Cox models. The second measure was the mean of |*b* − 1|, the distance of the slope from 1. Internal validation refers to other observations from the development units, external validation to the held-out unit. An asterisk denotes a primary comparator. The LASSO with the largest penalty within one standard error and *E_shrink_* are not shown.

|  | Loss |  | \|*b* − 1\| |  |
|---|---|---|---|---|
| Comparator | Internal | External | Internal | External |
| Maximum likelihood | 13 / 2 / 1 | 14 / 2 / 0 | 10 / 6 / 0 | 9 / 4 / 3 |
| Firth | 10 / 0 / 0 | 9 / 1 / 0 | 7 / 3 / 0 | 6 / 1 / 3 |
| Heuristic shrinkage<sup>*</sup> | 13 / 0 / 3 | 12 / 2 / 2 | 7 / 9 / 0 | 7 / 6 / 3 |
| Bootstrap shrinkage<sup>*</sup> | 13 / 0 / 3 | 11 / 2 / 3 | 7 / 5 / 4 | 6 / 4 / 6 |
| Ridge, CV<sup>*</sup> | 9 / 5 / 2 | 5 / 8 / 3 | 11 / 4 / 1 | 11 / 4 / 1 |
| Ridge, AIC<sup>*</sup> | 12 / 4 / 0 | 10 / 6 / 0 | 8 / 8 / 0 | 8 / 5 / 3 |
| Evidence ridge<sup>*</sup> | 9 / 6 / 1 | 8 / 5 / 3 | 3 / 10 / 3 | 2 / 8 / 6 |
| LASSO, CV<sup>*</sup> | 12 / 3 / 1 | 11 / 4 / 1 | 7 / 6 / 3 | 7 / 6 / 3 |
| Elastic net, CV<sup>*</sup> | 9 / 4 / 3 | 8 / 4 / 4 | 7 / 5 / 4 | 8 / 5 / 3 |
| *E<sub>LASSO</sub>* | 9 / 4 / 3 | 11 / 2 / 3 | 1 / 10 / 5 | 4 / 6 / 6 |

For new patients from the development regions of GUSTO-I, mean log-loss for *E_ridge_* was 217 per 1000, compared to 254 per 1000 for the model without predictors. None of the primary comparators differed from *E_ridge_* by more than 1.3 per 1000 in GUSTO-I. The median improvement in loss on internal validation, over all datasets and EPV levels, was 0.13 per 1000 relative to cross-validated ridge and 0.06 relative to evidence ridge. The improvement over uniform shrinkage was larger for small sample sizes and where maximum likelihood often failed to converge. For example, with 132 to 150 patients from UCI Heart, *E_ridge_* improved on heuristic and bootstrap shrinkage by 35 and 21 per 1000 respectively. With EPV 5 on IST and TrialBench, the improvement over uniform shrinkage was 12 to 22 per 1000.

Taking medians over samples for each held-out unit, and then over units, the calibration slope of *E_ridge_* ranged from 1.00 to 1.07 over the 16 combinations of dataset and EPV. The corresponding ranges were 0.95 to 1.05 (evidence ridge), 0.87 to 1.04 (bootstrap shrinkage), 1.01 to 1.16 (cross-validated ridge) and 0.61 to 0.96 (maximum likelihood). *E_ridge_* had higher loss than cross-validated ridge for 2 combinations and higher than evidence ridge for 1, and never had higher loss than AIC-tuned ridge. Most of the poorer performance of *E_ridge_* was for NWTS and IST. For NWTS, a Cox model with 5 predictors, loss was lower using heuristic and bootstrap shrinkage at all 3 EPV levels. For IST, it was lower using elastic net and *E_LASSO_* at EPV 10 and 20.

Losses tended to be more similar between methods on external than internal validation. *E_ridge_* had lower loss than heuristic shrinkage for 12 of the 16 combinations, than bootstrap shrinkage and the LASSO for 11 each, and than AIC-tuned ridge for 10. It had lower loss than cross-validated ridge for 5 combinations and higher for 3, with no detectable difference for 8. Compared with evidence ridge, *E_ridge_* had lower loss for 8 and higher for 3.

As for internal validation, the slope of *E_ridge_* tended to be closer to 1 than that of cross-validated ridge (closer for 11 combinations, further away for 1) and AIC-tuned ridge (8 and 3). It was closer to 1 than bootstrap shrinkage for 6 combinations and further away for 6. Evidence ridge had a slope closer to 1 than *E_ridge_* for 6 combinations and further away for 2. For the 14 held-out regions of GUSTO-I, the median slope of *E_ridge_* was 1.04 or 1.05 at each EPV level, and most other methods had slopes closer to 1.

A few Cox models gave almost constant predictions, leading to extremely high slopes on internal and external validation, usually more than 100. Most of these were *E_ridge_* fits. As another summary less susceptible to such extreme values, we took the median over samples of the paired difference in |*b* − 1| in each validation unit (Supplement, Section S6). This measure favours *E_ridge_* in particular. With internal validation, only one primary comparator had a lower value than *E_ridge_* for any combination, namely cross-validated ridge for NWTS with EPV 20. With external validation, each primary comparator had a lower value than *E_ridge_* for 1 to 4 of the 16 combinations.

With 10 EPV, the median slopes of *E_ridge_* in the 14 held-out regions of GUSTO-I ranged from 0.89 to 1.21, compared to 1.00 to 1.04 on the corresponding internal validation (Figure 5). In contrast, within any one region, the range of median slopes over 9 shrinkage and selection methods was typically only 0.07. Over the 15 countries in IST, the range for *E_ridge_* was 0.68 to 1.32, compared to a typical range of 0.17 over methods within a country. The 2 held-out studies for NWTS differed by 0.19, compared to a typical 0.06 over methods. For TrialBench, the ranges over the 5 validation periods and over methods were similar, 0.20 and 0.15. For UCI Heart and for Rotterdam and GBSG, there was more variation over methods than between the 2 validation units. Median slopes tended to be high or low together over the validation units for GUSTO-I, IST and TrialBench. Correlations between *E_ridge_* and maximum likelihood, bootstrap shrinkage, cross-validated ridge and evidence ridge were all 0.96 or higher, at each EPV level.

**Figure 5.**
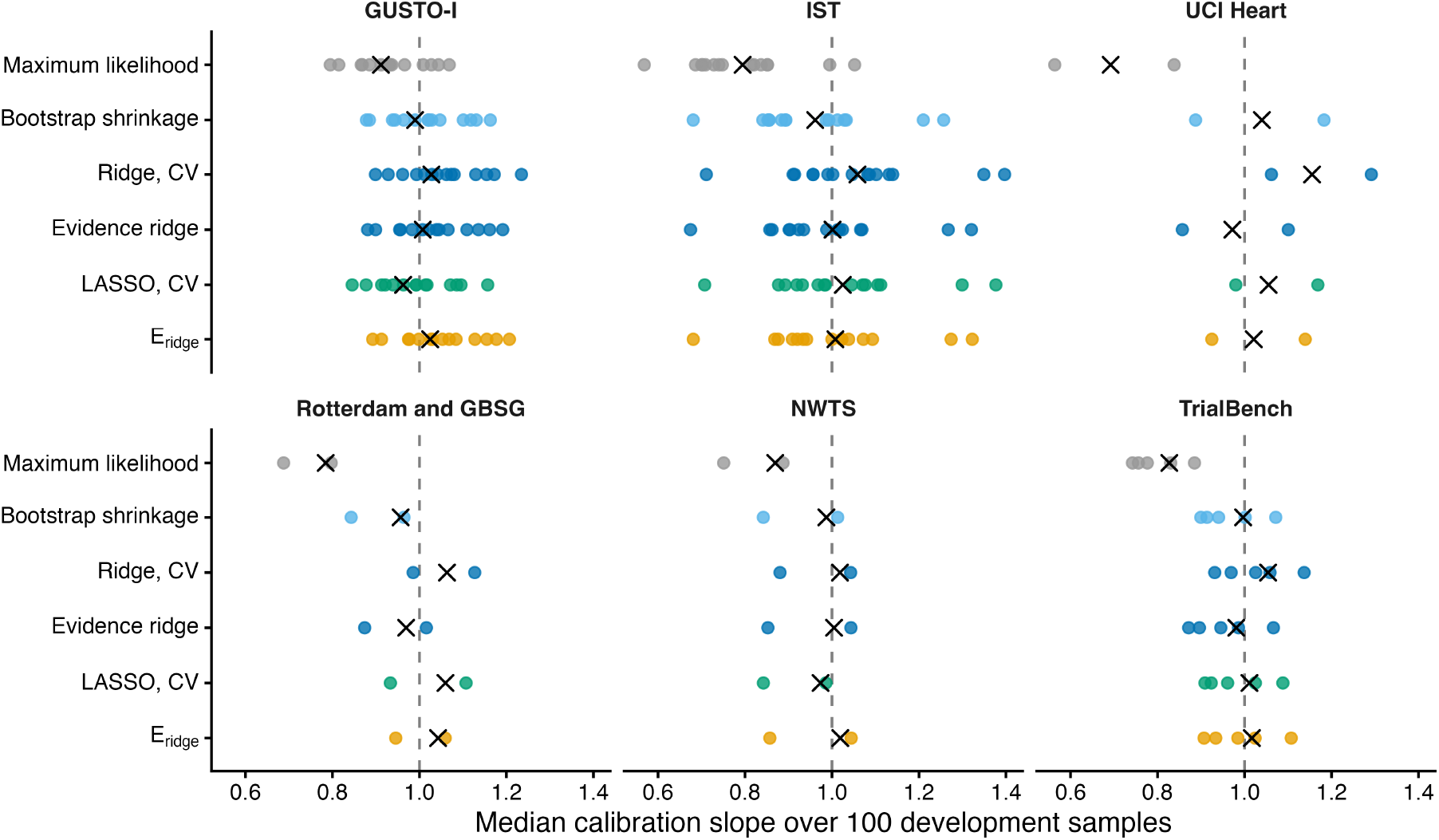
Calibration slopes in the development population and in held-out units, for 10 events per candidate degree of freedom (EPV), or EPV 5 for UCI Heart, the maximum possible there. Each coloured point shows the median slope over 100 models for one held-out unit, developed on the other units. Black crosses show internal validation of the same models, that is, the median over samples within each split, and then over splits. A slope of 1 is indicated by the dashed line. Held-out units are regions, countries, centres, cohorts, studies or periods of registration. There are two held-out units each for UCI Heart, NWTS, and Rotterdam and GBSG. The six methods are coloured as in Figure 2.

When the outcome was randomly permuted, none of the methods was better than the intercept-only model. Excess loss compared with that model ranged from 0.2 to 1.9 per 1000 for *E_ridge_* and 2.0 to 87.5 for ML on internal validation. On external validation the ranges were 0.3 to 2.3 and 2.8 to 168.

## Discussion

We asked whether the prediction errors made as a development sample grows can guide shrinkage and variable selection, and whether this leads to improved calibration in validation datasets. We expected shrinkage or variable selection based on epiplexity to improve both calibration and loss against every prespecified primary comparator. None of our three hypotheses was supported.

With three events per candidate predictor, the median calibration slope for *E_ridge_* was close to 1 in each of 12 scenarios, which combined four numbers of candidate predictors (5 to 50) with three patterns of true effects. An investigator developing a model usually has just one sample. In our simulations only 32% of individual samples gave slopes between 0.9 and 1.1. Bootstrap shrinkage gave 38%, at the cost of greater average log-loss. The rule used to choose the ridge penalty made little difference to average loss.

With 100 patients, block selection frequently gave the same predicted risk for every patient. With 500 patients and the correct number of blocks, the procedure recovered almost all the signal blocks. In GUSTO-I and IST, the two datasets with the most external validation units, calibration varied more across populations than across methods.

### Choosing the degree of shrinkage

Shrinkage aims to reduce overfitting, so that predictions are better calibrated and more accurate in new patients.^10^ With 3 events per candidate predictor, *E_ridge_* gave median slopes of 0.95 to 1.09. Only about one-third of its individual slopes, however, were 0.9 to 1.1. Similar variation in calibration in small samples was noted previously for a range of methods, although with overall improvement in calibration.^50,51^ With small or sparse data, the amount of penalisation selected has been shown to be highly variable and inversely related to the optimal amount.^53^ We did not investigate how far individual amounts of penalisation were from optimal. Applying Firth’s method to reduce bias in estimated coefficients^49^ had only a small effect on slopes, as noted previously.^51^ Its median slopes were 0.70 to 0.78 at EPV 3.

Log-loss was similar with ridge where the penalty was selected by code length or by cross-validation. The negative log marginal likelihood is equivalent to summing cross-validation losses over increasing sizes of training set under Bayesian prediction,^64^ and *E_ridge_* approximates Bayesian prediction using one model per group of observations. However, the amount of shrinkage applied differed. Cross-validated ridge tended to shrink too much at every EPV level, with median slopes 1.10 to 1.25 at EPV 3. Mean distance of slope from 1 was smaller for evidence ridge than *E_ridge_* in 26 out of 48 scenarios, compared with 11 where it was smaller for *E_ridge_*. In smoothing models, other authors have also noted more stable amounts of penalisation with criteria based on the likelihood, compared to generalised cross-validation.^65,66^

For models fitted to convergence, selecting the penalty to minimise prequential code length is an application of predictive MDL.^61,62^ When there are few events, a run of poor predictions early in the learning curve may favour a large penalty and contribute to the variability of *E_ridge_*. Integrating over the coefficient distribution makes evidence ridge independent of patient order.^64^ Even so, it sometimes gave nearly constant predictions and slopes higher than those for both *E_ridge_* and AIC-tuned ridge.

Uniformly multiplying all coefficients by a positive constant has no effect on the ordering of individuals’ risks.^10^ Ridge regression may alter this order because it shrinks most along linear combinations of coefficients poorly determined by the data.^36,41^ Ridge tuned by code length, CV, AIC or marginal likelihood gave slightly higher concordance (0.771 to 0.773) than uniform shrinkage (0.761) with EPV 3. Even with a uniform shrinkage factor optimised with the validation data, *E_ridge_* gave lower loss in 28 of the 48 scenarios, compared with 16 giving higher loss. Log-loss reflects favourable changes to ordering as well as calibration.^55^ The shrinkage factor with bootstrap was 0.20 or more, so avoiding nearly constant predictions, often giving slopes closer to 1 at low EPV. Calibration would be expected to be important if treatment is allocated according to predicted risk.^23^

### Choosing predictors when few carry signal

In the first simulation study the LASSO, which removes variables, had an advantage over *E_ridge_* when many predictors were unrelated to the outcome, as others have found.^101^ Elimination of variables with *P* > 0.157, which approximates selection by AIC, gave worse results than *E_ridge_* at EPV 5 and better results at EPV 10. An earlier study compared several cut-offs with shrinkage of all variables, and elimination at P < 0.05 was clearly inferior.^28^ Clinical knowledge and assumptions about causal relationships can guide which variables become candidates in the first place.^24^ One review advises against data-driven selection with 10 or fewer events per candidate variable. With 10 to 25 it recommends selection combined with shrinkage, or a penalised method such as the LASSO, and a check on the stability of the selected variables.^24^ At these sample sizes its authors prefer backward elimination using AIC, a preference they base partly on their own experience.^24^ Selected models and the predictions made from them can be unstable, as other studies have also found.^29,30^

With 1000 variables and 250 patients, the result depended on how the signal was distributed. *E_block_* had more excess log-loss than ridge and principal components regression when the signal was sparse, and a similar loss when it was spread. Among the methods that used no information about the underlying blocks, principal components regression had the least excess log-loss in this setting, and ridge regression had only slightly more. For survival prediction from microarray data, ridge and other methods based on linear combinations of variables have also outperformed simple selection methods.^37^ Ranking blocks by their best univariable model did about as well as ranking them by code length. Some other approaches based on linear combinations also begin with a univariable ranking of the variables,^102^ and averages over groups of related variables have been investigated before.^72^

*E_block_* decides which groups of variables to include and how many. Our comparison with other rankings bears on the first decision only. Each ranking was given as many blocks as *E_block_* had chosen, so the criterion for adding a further block was not assessed, and the patients were in different orders from those used by *E_block_*. With 20 possible blocks, the code length has to fall by around 6 nats before the first block is included. With 100 patients most *E_block_* models included no variables, as may be expected of a BIC-type criterion in small samples.^62^ Some of these empty models may result from undetected failures of glmnet. With 500 patients *E_block_* was within 1.1 per 1000 of the oracle loss. It had been supplied with the number of blocks, as it was in the 2 Cox model examples, where it had the best integrated Brier score of the feasible methods.

In 17 out of 24 combinations with missing data, *E_block_* had more excess log-loss than cross-validated ridge. In the remainder there was no detectable difference. The method of imputation mattered as well. Low-rank imputation always gave *E_block_* lower loss than imputation by the median of each predictor, including when half the values in affected blocks were missing, although we did not compare the two directly. For microarray data, low-rank and nearest-neighbour imputation have been described as more accurate than row means.^82^

### Calibration in external populations

In GUSTO-I at 10 EPV, *E_ridge_* had median slopes of 1.00 to 1.04 in other patients from the development regions. In held-out regions the range widened to 0.89 to 1.21. In IST and NWTS, too, the validation population was more important than the choice of shrinkage or selection method. In UCI Heart, and in Rotterdam and GBSG, the choice of method was more important than the 2 validation units, and in TrialBench the two were comparable. Where the median slope of one method was high in a validation unit of GUSTO-I, IST or TrialBench, the slopes of the other methods tended to be high too, and likewise for low slopes. This held for 5 methods including *E_ridge_*, with correlations of at least 0.96.

Shrinkage addresses overfitting within the development population. A model may still calibrate poorly elsewhere, because patients, measurements and the prevalence of risk factors differ.^103,104^ How much calibration varies between populations can be examined during development, by leaving out an area, centre, time period or similar unit.^105,106^ Once the intended setting is known, calibration can be assessed in the required populations and adjusted if appropriate.^10,104^ Good calibration within the development population therefore does not show that a model is ready for use, whichever shrinkage method was used. The model must be tested in each new setting and reassessed over time, because patients and measurements change.^103^

### Strengths

This study had four main strengths. First, all methods were applied to the same development samples, so any observed differences in calibration or log loss were not due to heterogeneous samples, enabling us to calculate paired differences and their MCSEs.^79^ Second, a number of established methods were available for comparison, including shrinkage procedures for small samples^10^ and Firth’s correction, both with and without re-estimating the intercept.^77^ Evidence ridge was also added, allowing comparison of the Bayesian code length with the plug-in approximation used for *E_ridge_*. Third, very large samples were used for validation in both simulations, 100,000 and 10,000 observations per scenario respectively. For binary outcomes this allowed direct comparison of predicted risk with the true probability, avoiding additional variation from the binomial distribution. Slopes and Brier scores for the Cox model were obtained from the simulated times to event. Finally, all models in the empirical study were validated in two ways, using other observations from the same units and in an entirely separate region, country, centre, cohort, study or period of registration, following Steyerberg and Harrell.^105^

### Limitations

Data generated in the first simulation were fairly restricted, with all predictors standard normal, correlations low to moderate, and all effects linear except in one variation with omitted terms. Results could differ for other distributions and non-linear effects. There were only 2 scenarios with any selection, and with 6 true predictors out of 20 in both there is little basis on which to judge how often or when backward selection would be adequate. There were also few scenarios with a Cox model, four in simulation 1 and two in simulation 2.

Some comparisons were also imprecise or open to chance. Several models produced almost constant predictions, resulting in imprecise mean slopes when EPV was 3 or 5. Some detectable differences would be expected by chance alone given the number of comparisons, and many of the ‘improvements’ were of less than 1 in 1000. Some comparisons in simulation 1 were influenced by the numerical slopes returned for constant predictions. Excluding these can itself favour methods tending to give constant predictions.

A number of features of simulation 2 would be expected to favour particular methods. All methods based on blocks benefited from knowing the correct number of blocks. Except for the two highly correlated noise blocks, designed to dominate the first components, the 3 signal blocks explained more variation than the other blocks, which probably favoured principal components regression. Omitting constant predictions from the comparison of slopes favoured *E_block_*. Finally, group LASSO, the method over which *E_block_* had its clearest advantage, performed barely better than chance in discrimination.

A number of other features of the second simulation could not be traced to their cause. If glmnet failed, an intercept-only fit was substituted, with no indication of this. It was therefore impossible to distinguish such a fit from a failure to select any predictors. Neither the blocks selected nor their respective contributions to the decrease in training loss and the increase in estimated epiplexity could be recovered. The order of patients was different for *E_block_* than for the alternative rankings, so this comparison does not reflect ranking alone. All CV folds used the same preprocessing, and it was not possible to identify the exact versions of the software used in the full run.

There were also limitations to the empirical study. Only 2 external units were available for 3 of the 6 datasets, and development samples were small fractions of much larger pools of observations, with internal validation in the same units. The MCSEs therefore reflect only variation in the choice of development sample. Maximum likelihood failed to converge in 92% of samples for IST, so most ML and subsequent shrinkage fits there were based on a weakly penalised ridge. For TrialBench, where the units are trials, we used the number of patients actually enrolled, which would not be known until the trial had ended, so results may overstate achievable performance at the time of registration. Finally, the penalty scale in *E_ridge_* is based on a large-sample approximation for a single coefficient.

### Future directions

For future research on tuning, we would suggest marginal likelihood (evidence ridge) as the reference method for choosing the penalty in ridge regression. In simulation 1 its median slopes were usually closest to 1, its loss was similar to that of *E_ridge_*, and it does not depend on the ordering of patients. Only one optimisation is required, and it is straightforward to allow varying degrees of shrinkage for different groups of variables,^66^ which may reduce its disadvantage relative to LASSO when few variables are relevant. However, estimates of shrinkage will be imprecise with small numbers of events. Prespecified degrees of shrinkage have been reported to be very successful, even in sparse data, given plausible prior assumptions.^53^ Further simulation over a range of EPV, number of true effects and correlation of predictors, with attention to the stability of the final selected model, may help determine when backward selection would be preferable to LASSO and ridge regression.^24,30^

We do not know how the stopping rule used by *E_block_* performs when the true number of blocks is unknown. In any follow-up simulation, we would first wish to remove 2 limitations of the current comparison, namely that the order of patients differs according to the ranking, and that failures of glmnet cannot be distinguished from empty selections. It would then be of interest to compare *E_block_* with simple averaging within clusters and with several variants of supervised principal components,^72,102^ over a range of numbers of blocks.

It may also be helpful to apply epiplexity to compare the datasets available for developing a model. Applying some standard analysis (for example, all terms selected by some rule, in a Cox model) to a range of datasets, we could examine which features of the learning curves are associated with good external performance. This could guide the selection of public datasets, the choice of datasets for sensitivity analyses in an individual participant data meta-analysis,^107^ and the number of observations required.^56^ Epiplexity has already been suggested in machine learning as a criterion to select good subsets for training,^108^ where a large value would be desirable. For choosing shrinkage and selecting variables, however, high epiplexity is not the goal, and we have minimised the total prequential code length instead. Epiplexity is not by itself a measure of generalisation.^54^ External performance will also depend on differences between patients and in the availability and measurement of predictors,^104^ which are confounded with any difference in amount of information.

### Implications for clinical prediction

With 5–50 candidate predictors and few events, there appears to be little advantage in choosing the ridge penalty with one technique over another. At 3–5 EPV, ridge with the penalty selected by CV, AIC or marginal likelihood, all available in standard software,^66,71,98^ generally gave less loss than uniform shrinkage or Firth’s correction. These two approaches may therefore be less suitable if the aim is to minimise loss in small samples. In the simulations, marginal likelihood tended to give median slopes nearest 1, and CV tended to over-shrink. LASSO and related methods usually predicted better than ridge when effects were sparse. With 20 EPV, all methods in Table 3 except *E_ridge_* on the per-patient scale had similar mean losses, within 1 nat per 1000 patients. The factors estimated by *E_shrink_* were unreliable with few events per candidate predictor. Further work is required to determine how best to apply *E_block_* when the number of blocks is unknown.

Predicted risks for a new individual may vary according to (1) the sample which was used to develop the model, and (2) the population in which it is applied and to which the new individual belongs. The first source of variation can be mitigated by a prespecified sample size calculation.^11^ It would also be useful to report the variability of predicted risks for individual patients^30^ and the learning curve,^56^ which indicate how sensitive the estimates are to the available data. Models may remain considerably miscalibrated even after tuning if they were developed on small samples.^50^

In our simulations, the number of events per predictor was more important than the particular choice among established shrinkage methods. For three of the six empirical datasets there was greater variation in calibration between populations than between methods. Larger multicentre studies should validate predictions in patients similar to those in whom they will be used. Before relying on a predicted risk, clinicians and investigators should check its agreement with local experience and observed outcomes, and then recalibrate or otherwise update the model if necessary.^103^

## Data Availability

All data produced are available online at: https://github.com/wmotte/epiplexity_in_clinical_prediction_models

https://github.com/resplab/predtools

https://datashare.ed.ac.uk/handle/10283/124

https://doi.org/10.24432/C52P4X

https://cran.r-project.org/package=survival

https://doi.org/10.5281/zenodo.15455785

## References

1. Herm J. Lamberink, Willem M. Otte, Ada T. Geerts, Milen Pavlovic, Julio Ramos-Lizana, Anthony G. Marson, Jan Overweg, Letícia Sauma, Luigi M. Specchio, Michael Tennison, Tania M. O. Cardoso, Shlomo Shinnar, Dieter Schmidt, Karin Geleijns, and Kees P. J. Braun. Individualised prediction model of seizure recurrence and long-term outcomes after withdrawal of antiepileptic drugs in seizure-free patients: a systematic review and individual participant data meta-analysis. Lancet Neurology, 16 (7): 523–531, 2017. doi:10.1016/S1474-4422(17)30114-X.

2. Lois G. Kim, Tony L. Johnson, Anthony G. Marson, and David W. Chadwick. Prediction of risk of seizure recurrence after a single seizure and early epilepsy: further results from the MESS trial. Lancet Neurology, 5 (4): 317–322, 2006. doi:10.1016/S1474-4422(06)70383-0.

3. L. J. Bonnett, C. Tudur-Smith, P. R. Williamson, and A. G. Marson. Risk of recurrence after a first seizure and implications for driving: further analysis of the multicentre study of early epilepsy and single seizures. BMJ, 341: c6477, 2010. doi:10.1136/bmj.c6477.

4. Lara Jehi, Ruta Yardi, Kevin Chagin, Laura Tassi, Giorgio Lo Russo, Gregory Worrell, Wei Hu, Fernando Cendes, Marcia Morita, Fabrice Bartolomei, Patrick Chauvel, Imad Najm, Jorge Gonzalez-Martinez, William Bingaman, and Michael W. Kattan. Development and validation of nomograms to provide individualised predictions of seizure outcomes after epilepsy surgery: a retrospective analysis. Lancet Neurology, 14 (3): 283–290, 2015. doi:10.1016/S1474-4422(14)70325-4.

5. Karel G. M. Moons, Patrick Royston, Yvonne Vergouwe, Diederick E. Grobbee, and Douglas G. Altman. Prognosis and prognostic research: what, why, and how? BMJ, 338: b375, 2009. doi:10.1136/bmj.b375.

6. Corey Ratcliffe, Vishnav Pradeep, Anthony Marson, Simon S. Keller, and Laura J. Bonnett. Clinical prediction models for treatment outcomes in newly diagnosed epilepsy: a systematic review. Epilepsia, 65 (7): 1811–1846, 2024. doi:10.1111/epi.17994.

7. Alyssa A. Federico, Mandavi Kashyap, Chantelle Q. Y. Lin, Karl M. Klein, Olayinka I. Arimoro, and Samuel Wiebe. Can we predict surgical outcomes: a systematic review and critical appraisal of clinical prediction models in epilepsy surgery. Epilepsia, 67 (8): 3955–3966, 2026. doi:10.1002/epi.70274.

8. Benjamin S. Wessler, Jessica Paulus, Christine M. Lundquist, Muhammad Ajlan, Zuhair Natto, William A. Janes, Nitin Jethmalani, Gowri Raman, Jennifer S. Lutz, and David M. Kent. Tufts PACE clinical predictive model registry: update 1990 through 2015. Diagnostic and Prognostic Research, 1: 20, 2017. doi:10.1186/s41512-017-0021-2.

9. Johanna A. A. G. Damen, Lotty Hooft, Ewoud Schuit, Thomas P. A. Debray, Gary S. Collins, Ioanna Tzoulaki, Camille M. Lassale, George C. M. Siontis, Virginia Chiocchia, Corran Roberts, Michael Maia Schlüssel, Stephen Gerry, James A. Black, Pauline Heus, Yvonne T. van der Schouw, Linda M. Peelen, and Karel G. M. Moons. Prediction models for cardiovascular disease risk in the general population: systematic review. BMJ, 353: i2416, 2016. doi:10.1136/bmj.i2416.

10. Ewout W. Steyerberg. *Clinical Prediction Models: A Practical Approach to Development, Validation, and Updating*. Statistics for Biology and Health. Springer, Cham, 2nd edition, 2019. doi:10.1007/978-3-030-16399-0.

11. Richard D. Riley, Joie Ensor, Kym I. E. Snell, Frank E. Harrell, Jr., Glen P. Martin, Johannes B. Reitsma, Karel G. M. Moons, Gary Collins, and Maarten van Smeden. Calculating the sample size required for developing a clinical prediction model. BMJ, 368: m441, 2020. doi:10.1136/bmj.m441.

12. Laure Wynants, Ben Van Calster, Gary S. Collins, Richard D. Riley, Georg Heinze, Ewoud Schuit, Marc M. J. Bonten, Darren L. Dahly, Johanna A. A. Damen, Thomas P. A. Debray, Valentijn M. T. de Jong, Maarten De Vos, Paul Dhiman, Maria C. Haller, Michael O. Harhay, Liesbet Henckaerts, Pauline Heus, Michael Kammer, Nina Kreuzberger, Anna Lohmann, Kim Luijken, Jie Ma, Glen P. Martin, David J. McLernon, Constanza L. Andaur Navarro, Johannes B. Reitsma, Jamie C. Sergeant, Chunhu Shi, Nicole Skoetz, Luc J. M. Smits, Kym I. E. Snell, Matthew Sperrin, René Spijker, Ewout W. Steyerberg, Toshihiko Takada, Ioanna Tzoulaki, Sander M. J. van Kuijk, Bas van Bussel, Iwan C. C. van der Horst, Florien S. van Royen, Jan Y. Verbakel, Christine Wallisch, Jack Wilkinson, Robert Wolff, Lotty Hooft, Karel G. M. Moons, and Maarten van Smeden. Prediction models for diagnosis and prognosis of covid-19: systematic review and critical appraisal. BMJ, 369: m1328, 2020. doi:10.1136/bmj.m1328.

13. Constanza L. Andaur Navarro, Johanna A. A. Damen, Toshihiko Takada, Steven W. J. Nijman, Paula Dhiman, Jie Ma, Gary S. Collins, Ram Bajpai, Richard D. Riley, Karel G. M. Moons, and Lotty Hooft. Risk of bias in studies on prediction models developed using supervised machine learning techniques: systematic review. BMJ, 375: n2281, 2021. doi:10.1136/bmj.n2281.

14. P. Peduzzi, J. Concato, E. Kemper, T. R. Holford, and A. R. Feinstein. A simulation study of the number of events per variable in logistic regression analysis. Journal of Clinical Epidemiology, 49 (12): 1373–1379, 1996. doi:10.1016/s0895-4356(96)00236-3.

15. Richard D. Riley, Kym I. E. Snell, Joie Ensor, Danielle L. Burke, Frank E. Harrell, Jr., Karel G. M. Moons, and Gary S. Collins. Minimum sample size for developing a multivariable prediction model: PART II – binary and time-to-event outcomes. Statistics in Medicine, 38 (7): 1276–1296, 2019. doi:10.1002/sim.7992.

16. Gary S. Collins, Paula Dhiman, Jie Ma, Michael M. Schlussel, Lucinda Archer, Ben Van Calster, Frank E. Harrell, Jr., Glen P. Martin, Karel G. M. Moons, Maarten van Smeden, Matthew Sperrin, Garrett S. Bullock, and Richard D. Riley. Evaluation of clinical prediction models (part 1): from development to external validation. BMJ, 384: e074819, 2024a. doi:10.1136/bmj-2023-074819.

17. Gary S. Collins, Karel G. M. Moons, Paula Dhiman, Richard D. Riley, Andrew L. Beam, Ben Van Calster, Marzyeh Ghassemi, Xiaoxuan Liu, Johannes B. Reitsma, Maarten van Smeden, Anne-Laure Boulesteix, Jennifer Catherine Camaradou, Leo Anthony Celi, Spiros Denaxas, Alastair K. Denniston, Ben Glocker, Robert M. Golub, Hugh Harvey, Georg Heinze, Michael M. Hoffman, André Pascal Kengne, Emily Lam, Naomi Lee, Elizabeth W. Loder, Lena Maier-Hein, Bilal A. Mateen, Melissa D. McCradden, Lauren Oakden-Rayner, Johan Ordish, Richard Parnell, Sherri Rose, Karandeep Singh, Laure Wynants, and Patricia Logullo. TRIPOD+AI statement: updated guidance for reporting clinical prediction models that use regression or machine learning methods. BMJ, 385: e078378, 2024b. doi:10.1136/bmj-2023-078378.

18. Orestis Efthimiou, Michael Seo, Konstantina Chalkou, Thomas Debray, Matthias Egger, and Georgia Salanti. Developing clinical prediction models: a step-by-step guide. BMJ, 386: e078276, 2024. doi:10.1136/bmj-2023-078276.

19. Paula Dhiman, Jie Ma, Cathy Qi, Garrett Bullock, Jamie C. Sergeant, Richard D. Riley, and Gary S. Collins. Sample size requirements are not being considered in studies developing prediction models for binary outcomes: a systematic review. BMC Medical Research Methodology, 23 (1): 188, 2023. doi:10.1186/s12874-023-02008-1.

20. Robert F. Wolff, Karel G. M. Moons, Richard D. Riley, Penny F. Whiting, Marie Westwood, Gary S. Collins, Johannes B. Reitsma, Jos Kleijnen, and Sue Mallett. PROBAST: a tool to assess the risk of bias and applicability of prediction model studies. Annals of Internal Medicine, 170 (1): 51– 58, 2019. doi:10.7326/M18-1376.

21. F. E. Harrell, Jr., K. L. Lee, and D. B. Mark. Multivariable prognostic models: issues in developing models, evaluating assumptions and adequacy, and measuring and reducing errors. Statistics in Medicine, 15 (4): 361–387, 1996. doi:10.1002/(SICI)1097-0258(19960229)15:4<361::AID-SIM168>3.0.CO;2-4.

22. Ben Van Calster, Daan Nieboer, Yvonne Vergouwe, Bavo De Cock, Michael J. Pencina, and Ewout W. Steyerberg. A calibration hierarchy for risk models was defined: from utopia to empirical data. Journal of Clinical Epidemiology, 74: 167–176, 2016. doi:10.1016/j.jclinepi.2015.12.005.

23. Ben Van Calster, David J. McLernon, Maarten van Smeden, Laure Wynants, and Ewout W. Steyerberg. Calibration: the Achilles heel of predictive analytics. BMC Medicine, 17 (1): 230, 2019. doi:10.1186/s12916-019-1466-7.

24. Georg Heinze, Christine Wallisch, and Daniela Dunkler. Variable selection – a review and recommendations for the practicing statistician. Biometrical Journal, 60 (3): 431–449, 2018. doi:10.1002/bimj.201700067.

25. Walter Bouwmeester, Nicolaas P. A. Zuithoff, Susan Mallett, Mirjam I. Geerlings, Yvonne Vergouwe, Ewout W. Steyerberg, Douglas G. Altman, and Karel G. M. Moons. Reporting and methods in clinical prediction research: a systematic review. PLoS Medicine, 9 (5): 1–12, 2012. doi:10.1371/journal.pmed.1001221.

26. Yuan Luo, Xiaoni Chai, and Yunchen Li. Epilepsy prediction models for children and adolescents: a systematic review and meta-analysis. EClinicalMedicine, 90: 103602, 2025. doi:10.1016/j.eclinm.2025.103602.

27. G. W. Sun, T. L. Shook, and G. L. Kay. Inappropriate use of bivariable analysis to screen risk factors for use in multivariable analysis. Journal of Clinical Epidemiology, 49 (8): 907–916, 1996. doi:10.1016/0895-4356(96)00025-x.

28. 28. E. W. Steyerberg, M. J. Eijkemans, F. E. Harrell, Jr., and J. D. Habbema. Prognostic modelling with logistic regression analysis: a comparison of selection and estimation methods in small data sets. Statistics in Medicine, 19 (8): 1059–1079, 2000. doi:10.1002/(sici)1097-0258(20000430)19:8<1059::aid-sim412>3.0.co;2-0.

29. Peter C. Austin and Jack V. Tu. Automated variable selection methods for logistic regression produced unstable models for predicting acute myocardial infarction mortality. Journal of Clinical Epidemiology, 57 (11): 1138–1146, 2004. doi:10.1016/j.jclinepi.2004.04.003.

30. Richard D. Riley and Gary S. Collins. Stability of clinical prediction models developed using statistical or machine learning methods. Biometrical Journal, 65 (8): e2200302, 2023. doi:10.1002/bimj.202200302.

31. Stefan Michiels, Serge Koscielny, and Catherine Hill. Prediction of cancer outcome with microarrays: a multiple random validation strategy. Lancet, 365 (9458): 488–492, 2005. doi:10.1016/S0140-6736(05)17866-0.

32. 32. Camilla Mingzi Cao Xu, Maja Rou Marstrand-Joergensen, Drummond E-Wen McCulloch, and Lars H. Pinborg. Resting-state fMRI biomarkers of surgical outcome in temporal lobe epilepsy: network reorganization, rsfMRI-based prediction models, and cognition – a systematic review. Neuroscience and Biobehavioral Reviews, 192: 107057, 2026. doi:10.1016/j.neubiorev.2026.107057.

33. Liat Ein-Dor, Or Zuk, and Eytan Domany. Thousands of samples are needed to generate a robust gene list for predicting outcome in cancer. Proceedings of the National Academy of Sciences of the United States of America, 103 (15): 5923–5928, 2006. doi:10.1073/pnas.0601231103.

34. Christophe Ambroise and Geoffrey J. McLachlan. Selection bias in gene extraction on the basis of microarray gene-expression data. Proceedings of the National Academy of Sciences of the United States of America, 99 (10): 6562–6566, 2002. doi:10.1073/pnas.102102699.

35. Richard Simon, Michael D. Radmacher, Kevin Dobbin, and Lisa M. McShane. Pitfalls in the use of DNA microarray data for diagnostic and prognostic classification. Journal of the National Cancer Institute, 95 (1): 14–18, 2003. doi:10.1093/jnci/95.1.14.

36. Trevor Hastie, Robert Tibshirani, and Jerome Friedman. *The Elements of Statistical Learning: Data Mining, Inference, and Prediction*. Springer Series in Statistics. Springer, New York, 2nd edition, 2009. doi:10.1007/978-0-387-84858-7.

37. H. M. Bøvelstad, S. Nygård, H. L. Størvold, M. Aldrin, Ø. Borgan, A. Frigessi, and O. C. Lingjaerde. Predicting survival from microarray data – a comparative study. Bioinformatics, 23 (16): 2080–2087, 2007. doi:10.1093/bioinformatics/btm305.

38. Matthew Sperrin, Glen P. Martin, Rose Sisk, and Niels Peek. Missing data should be handled differently for prediction than for description or causal explanation. Journal of Clinical Epidemiology, 125: 183–187, 2020. doi:10.1016/j.jclinepi.2020.03.028.

39. Rose Sisk, Matthew Sperrin, Niels Peek, Maarten van Smeden, and Glen Philip Martin. Imputation and missing indicators for handling missing data in the development and deployment of clinical prediction models: a simulation study. Statistical Methods in Medical Research, 32 (8): 1461–1477, 2023. doi:10.1177/09622802231165001.

40. Menelaos Pavlou, Gareth Ambler, Shaun R. Seaman, Oliver Guttmann, Perry Elliott, Michael King, and Rumana Z. Omar. How to develop a more accurate risk prediction model when there are few events. BMJ, 351: h3868, 2015. doi:10.1136/bmj.h3868.

41. Arthur E. Hoerl and Robert W. Kennard. Ridge regression: biased estimation for nonorthogonal problems. Technometrics, 12 (1): 55–67, 1970. doi:10.1080/00401706.1970.10488634.

42. S. le Cessie and J. C. van Houwelingen. Ridge estimators in logistic regression. Journal of the Royal Statistical Society: Series C (Applied Statistics), 41 (1): 191–201, 1992. doi:10.2307/2347628.

43. Robert Tibshirani. Regression shrinkage and selection via the lasso. Journal of the Royal Statistical Society: Series B (Methodological), 58 (1): 267–288, 1996. doi:10.1111/j.2517-6161.1996.tb02080.x.

44. Robert Tibshirani. The lasso method for variable selection in the Cox model. Statistics in Medicine, 16 (4): 385–395, 1997. doi:10.1002/(SICI)1097-0258(19970228)16:4<385::AID-SIM380>3.0.CO;2-3.

45. Hui Zou and Trevor Hastie. Regularization and variable selection via the elastic net. Journal of the Royal Statistical Society: Series B (Statistical Methodology), 67 (2): 301–320, 2005. doi:10.1111/j.1467-9868.2005.00503.x.

46. Ming Yuan and Yi Lin. Model selection and estimation in regression with grouped variables. Journal of the Royal Statistical Society: Series B (Statistical Methodology), 68 (1): 49–67, 2006. doi:10.1111/j.1467-9868.2005.00532.x.

47. J. B. Copas. Regression, prediction and shrinkage. Journal of the Royal Statistical Society: Series B (Methodological), 45 (3): 311–335, 1983. doi:10.1111/j.2517-6161.1983.tb01258.x.

48. J. C. van Houwelingen and S. le Cessie. Predictive value of statistical models. Statistics in Medicine, 9 (11): 1303–1325, 1990. doi:10.1002/sim.4780091109.

49. David Firth. Bias reduction of maximum likelihood estimates. Biometrika, 80 (1): 27–38, 1993. doi:10.1093/biomet/80.1.27.

50. Richard D. Riley, Kym I. E. Snell, Glen P. Martin, Rebecca Whittle, Lucinda Archer, Matthew Sperrin, and Gary S. Collins. Penalization and shrinkage methods produced unreliable clinical prediction models especially when sample size was small. Journal of Clinical Epidemiology, 132: 88–96, 2021. doi:10.1016/j.jclinepi.2020.12.005.

51. Ben Van Calster, Maarten van Smeden, Bavo De Cock, and Ewout W. Steyerberg. Regression shrinkage methods for clinical prediction models do not guarantee improved performance: simulation study. Statistical Methods in Medical Research, 29 (11): 3166–3178, 2020. doi:10.1177/0962280220921415.

52. Glen P. Martin, Richard D. Riley, Gary S. Collins, and Matthew Sperrin. Developing clinical prediction models when adhering to minimum sample size recommendations: the importance of quantifying bootstrap variability in tuning parameters and predictive performance. Statistical Methods in Medical Research, 30 (12): 2545–2561, 2021. doi:10.1177/09622802211046388.

53. Hana Šinkovec, Georg Heinze, Rok Blagus, and Angelika Geroldinger. To tune or not to tune, a case study of ridge logistic regression in small or sparse datasets. BMC Medical Research Methodology, 21 (1): 199, 2021. doi:10.1186/s12874-021-01374-y.

54. Marc Finzi, Shikai Qiu, Yiding Jiang, Pavel Izmailov, J. Zico Kolter, and Andrew Gordon Wilson. From entropy to epiplexity: rethinking information for computationally bounded intelligence. *arXiv preprint arXiv:2601.03220*, 2026. doi:10.48550/arXiv.2601.03220.

55. Tilmann Gneiting and Adrian E. Raftery. Strictly proper scoring rules, prediction, and estimation. Journal of the American Statistical Association, 102 (477): 359–378, 2007. doi:10.1198/016214506000001437.

56. Evangelia Christodoulou, Maarten van Smeden, Michael Edlinger, Dirk Timmerman, Maria Wanitschek, Ewout W. Steyerberg, and Ben Van Calster. Adaptive sample size determination for the development of clinical prediction models. Diagnostic and Prognostic Research, 5 (1): 6, 2021. doi:10.1186/s41512-021-00096-5.

57. A. P. Dawid. Present position and potential developments: some personal views: statistical theory: the prequential approach. Journal of the Royal Statistical Society: Series A (General), 147 (2): 278–292, 1984. doi:10.2307/2981683.

58. J. Rissanen. Universal coding, information, prediction, and estimation. IEEE Transactions on Information Theory, 30 (4): 629–636, 1984. doi:10.1109/TIT.1984.1056936.

59. T. R. Holford. The analysis of rates and of survivorship using log-linear models. Biometrics, 36 (2): 299–305, 1980. doi:10.2307/2529982.

60. Peter D. Grünwald. *The Minimum Description Length Principle*. MIT Press, Cambridge, MA, 2007. doi:10.7551/mitpress/4643.001.0001.

61. Jorma Rissanen. Stochastic complexity and modeling. The Annals of Statistics, 14 (3): 1080– 1100, 1986. doi:10.1214/aos/1176350051.

62. Mark H. Hansen and Bin Yu. Model selection and the principle of minimum description length. Journal of the American Statistical Association, 96 (454): 746–774, 2001. doi:10.1198/016214501753168398.

63. David J. C. MacKay. Bayesian interpolation. Neural Computation, 4 (3): 415–447, 1992. doi:10.1162/neco.1992.4.3.415.

64. E. Fong and C. C. Holmes. On the marginal likelihood and cross-validation. Biometrika, 107 (2): 489–496, 2020. doi:10.1093/biomet/asz077.

65. Philip T. Reiss and R. Todd Ogden. Smoothing parameter selection for a class of semiparametric linear models. Journal of the Royal Statistical Society: Series B (Statistical Methodology), 71 (2): 505–523, 2009. doi:10.1111/j.1467-9868.2008.00695.x.

66. Simon N. Wood. Fast stable restricted maximum likelihood and marginal likelihood estimation of semiparametric generalized linear models. Journal of the Royal Statistical Society: Series B (Statistical Methodology), 73 (1): 3–36, 2011. doi:10.1111/j.1467-9868.2010.00749.x.

67. Peter Grünwald and Steven de Rooij. Asymptotic log-loss of prequential maximum likelihood codes. In Peter Auer and Ron Meir, editors, *Learning Theory: 18th Annual Conference on Learning Theory, COLT* 2005, volume 3559 of *Lecture Notes in Computer Science*, pages 652–667, Berlin, Heidelberg, 2005. Springer. doi:10.1007/11503415_44.

68. Jianming Ye. On measuring and correcting the effects of data mining and model selection. Journal of the American Statistical Association, 93 (441): 120–131, 1998. doi:10.1080/01621459.1998.10474094.

69. Bradley Efron. The estimation of prediction error: covariance penalties and cross-validation. Journal of the American Statistical Association, 99 (467): 619–632, 2004. doi:10.1198/016214504000000692.

70. Lucas Janson, William Fithian, and Trevor J. Hastie. Effective degrees of freedom: a flawed metaphor. Biometrika, 102 (2): 479–485, 2015. doi:10.1093/biomet/asv019.

71. Jerome Friedman, Trevor Hastie, and Rob Tibshirani. Regularization paths for generalized linear models via coordinate descent. Journal of Statistical Software, 33 (1): 1–22, 2010. doi:10.18637/jss.v033.i01.

72. Mee Young Park, Trevor Hastie, and Robert Tibshirani. Averaged gene expressions for regression. Biostatistics, 8 (2): 212–227, 2007. doi:10.1093/biostatistics/kxl002.

73. P. J. Verweij and H. C. van Houwelingen. Penalized likelihood in Cox regression. Statistics in Medicine, 13 (23-24): 2427–2436, 1994. doi:10.1002/sim.4780132307.

74. Georg Heinze and Michael Schemper. A solution to the problem of separation in logistic regression. Statistics in Medicine, 21 (16): 2409–2419, 2002. doi:10.1002/sim.1047.

75. P. J. Verweij and H. C. van Houwelingen. Cross-validation in survival analysis. Statistics in Medicine, 12 (24): 2305–2314, 1993. doi:10.1002/sim.4780122407.

76. Ioannis Kosmidis and David Firth. Jeffreys-prior penalty, finiteness and shrinkage in binomial-response generalized linear models. Biometrika, 108 (1): 71–82, 2021. doi:10.1093/biomet/asaa052.

77. Rainer Puhr, Georg Heinze, Mariana Nold, Lara Lusa, and Angelika Geroldinger. Firth’s logistic regression with rare events: accurate effect estimates and predictions? Statistics in Medicine, 36 (14): 2302–2317, 2017. doi:10.1002/sim.7273.

78. Patrick Breheny and Jian Huang. Group descent algorithms for nonconvex penalized linear and logistic regression models with grouped predictors. Statistics and Computing, 25 (2): 173–187, 2015. doi:10.1007/s11222-013-9424-2.

79. Tim P. Morris, Ian R. White, and Michael J. Crowther. Using simulation studies to evaluate statistical methods. Statistics in Medicine, 38 (11): 2074–2102, 2019. doi:10.1002/sim.8086.

80. Ralf Bender, Thomas Augustin, and Maria Blettner. Generating survival times to simulate Cox proportional hazards models. Statistics in Medicine, 24 (11): 1713–1723, 2005. doi:10.1002/sim.2059.

81. Donald B. Rubin. Inference and missing data. Biometrika, 63 (3): 581–592, 1976. doi:10.1093/biomet/63.3.581.

82. O. Troyanskaya, M. Cantor, G. Sherlock, P. Brown, T. Hastie, R. Tibshirani, D. Botstein, and R. B. Altman. Missing value estimation methods for DNA microarrays. Bioinformatics, 17 (6): 520– 525, 2001. doi:10.1093/bioinformatics/17.6.520.

83. J. A. Hartigan and M. A. Wong. Algorithm AS 136: a K-means clustering algorithm. Journal of the Royal Statistical Society: Series C (Applied Statistics), 28 (1): 100–108, 1979. doi:10.2307/2346830.

84. The GUSTO Investigators. An international randomized trial comparing four thrombolytic strategies for acute myocardial infarction. The New England Journal of Medicine, 329 (10): 673– 682, 1993. doi:10.1056/NEJM199309023291001.

85. International Stroke Trial Collaborative Group. The International Stroke Trial (IST): a randomised trial of aspirin, subcutaneous heparin, both, or neither among 19435 patients with acute ischaemic stroke. International Stroke Trial Collaborative Group. Lancet, 349 (9065): 1569–1581, 1997. doi:10.1016/S0140-6736(97)04011-7.

86. Peter A. G. Sandercock, Maciej Niewada, and Anna Członkowska. The International Stroke Trial database. Trials, 12: 101, 2011. doi:10.1186/1745-6215-12-101.

87. R. Detrano, A. Janosi, W. Steinbrunn, M. Pfisterer, J. J. Schmid, S. Sandhu, K. H. Guppy, S. Lee, and V. Froelicher. International application of a new probability algorithm for the diagnosis of coronary artery disease. The American Journal of Cardiology, 64 (5): 304–310, 1989. doi:10.1016/0002-9149(89)90524-9.

88. J. A. Foekens, H. A. Peters, M. P. Look, H. Portengen, M. Schmitt, M. D. Kramer, N. Brünner, F. Jänicke, M. E. Meijer-van Gelder, S. C. Henzen-Logmans, W. L. van Putten, and J. G. Klijn. The urokinase system of plasminogen activation and prognosis in 2780 breast cancer patients. Cancer Research, 60 (3): 636–643, 2000.

89. M. Schumacher, G. Bastert, H. Bojar, K. Hübner, M. Olschewski, W. Sauerbrei, C. Schmoor, C. Beyerle, R. L. Neumann, and H. F. Rauschecker. Randomized 2 x 2 trial evaluating hormonal treatment and the duration of chemotherapy in node-positive breast cancer patients. German Breast Cancer Study Group. Journal of Clinical Oncology, 12 (10): 2086–2093, 1994. doi:10.1200/JCO.1994.12.10.2086.

90. Patrick Royston and Douglas G. Altman. External validation of a Cox prognostic model: principles and methods. BMC Medical Research Methodology, 13: 33, 2013. doi:10.1186/1471-2288-13-33.

91. D. M. Green, N. E. Breslow, J. B. Beckwith, J. Z. Finklestein, P. E. Grundy, P. R. Thomas, T. Kim, S. J. Shochat, G. M. Haase, M. L. Ritchey, P. P. Kelalis, and G. J. D’Angio. Comparison between single-dose and divided-dose administration of dactinomycin and doxorubicin for patients with Wilms’ tumor: a report from the National Wilms’ Tumor Study Group. Journal of Clinical Oncology, 16 (1): 237–245, 1998. doi:10.1200/JCO.1998.16.1.237.

92. N. E. Breslow and N. Chatterjee. Design and analysis of two-phase studies with binary outcome applied to Wilms tumour prognosis. Journal of the Royal Statistical Society: Series C (Applied Statistics), 48 (4): 457–468, 1999. doi:10.1111/1467-9876.00165.

93. Jintai Chen, Yaojun Hu, Mingchen Cai, Yingzhou Lu, Yue Wang, Xu Cao, Miao Lin, Hongxia Xu, Jian Wu, Xiao Cao, Jimeng Sun, Yuqiang Li, Lucas Glass, Kexin Huang, Marinka Zitnik, and Tianfan Fu. TrialBench: multi-modal AI-ready datasets for clinical trial prediction. Scientific Data, 12 (1): 1564, 2025. doi:10.1038/s41597-025-05680-8.

94. Gary S. Collins, Emmanuel O. Ogundimu, and Douglas G. Altman. Sample size considerations for the external validation of a multivariable prognostic model: a resampling study. Statistics in Medicine, 35 (2): 214–226, 2016. doi:10.1002/sim.6787.

95. Hajime Uno, Tianxi Cai, Michael J. Pencina, Ralph B. D’Agostino, and L. J. Wei. On the C-statistics for evaluating overall adequacy of risk prediction procedures with censored survival data. Statistics in Medicine, 30 (10): 1105–1117, 2011. doi:10.1002/sim.4154.

96. E. Graf, C. Schmoor, W. Sauerbrei, and M. Schumacher. Assessment and comparison of prognostic classification schemes for survival data. Statistics in Medicine, 18 (17–18): 2529–2545, 1999. doi:10.1002/(SICI)1097-0258(19990915/30)18:17/18<2529::AID-SIM274>3.0.CO;2-5.

97. R Core Team. *R: A Language and Environment for Statistical Computing*. R Foundation for Statistical Computing, Vienna, Austria, 2026. URL https://www.R-project.org/. Version 4.6.1.

98. Frank E. Harrell, Jr. Regression Modeling Strategies. Springer Series in Statistics. Springer, Cham, second edition, 2015. doi:10.1007/978-3-319-19425-7.

99. Terry M. Therneau and Patricia M. Grambsch. *Modeling Survival Data: Extending the Cox Model*. Statistics for Biology and Health. Springer, New York, 2000. doi:10.1007/978-1-4757-3294-8.

100. Brice Ozenne, Anne Lyngholm Sørensen, Thomas Scheike, Christian Torp-Pedersen, and Thomas Alexander Gerds. riskRegression: predicting the risk of an event using Cox regression models. The R Journal, 9 (2): 440–460, 2017. doi:10.32614/RJ-2017-062.

101. Menelaos Pavlou, Gareth Ambler, Shaun Seaman, Maria De Iorio, and Rumana Z. Omar. Review and evaluation of penalised regression methods for risk prediction in low-dimensional data with few events. Statistics in Medicine, 35 (7): 1159–1177, 2016. doi:10.1002/sim.6782.

102. Eric Bair and Robert Tibshirani. Semi-supervised methods to predict patient survival from gene expression data. PLoS Biology, 2 (4): E108, 2004. doi:10.1371/journal.pbio.0020108.

103. Ben Van Calster, Ewout W. Steyerberg, Laure Wynants, and Maarten van Smeden. There is no such thing as a validated prediction model. BMC Medicine, 21 (1): 70, 2023. doi:10.1186/s12916-023-02779-w.

104. Thomas P. A. Debray, Yvonne Vergouwe, Hendrik Koffijberg, Daan Nieboer, Ewout W. Steyerberg, and Karel G. M. Moons. A new framework to enhance the interpretation of external validation studies of clinical prediction models. Journal of Clinical Epidemiology, 68 (3): 279–289, 2015. doi:10.1016/j.jclinepi.2014.06.018.

105. Ewout W. Steyerberg and Frank E. Harrell. Prediction models need appropriate internal, internal-external, and external validation. Journal of Clinical Epidemiology, 69: 245–247, 2016. doi:10.1016/j.jclinepi.2015.04.005.

106. Richard D. Riley, Joie Ensor, Kym I. E. Snell, Thomas P. A. Debray, Doug G. Altman, Karel G. M. Moons, and Gary S. Collins. External validation of clinical prediction models using big datasets from e-health records or IPD meta-analysis: opportunities and challenges. BMJ, 353: i3140, 2016. doi:10.1136/bmj.i3140.

107. Richard D. Riley, Paul C. Lambert, and Ghada Abo-Zaid. Meta-analysis of individual participant data: rationale, conduct, and reporting. BMJ, 340: c221, 2010. doi:10.1136/bmj.c221.

108. Ellen Su, Andres Potapczynski, Shikai Qiu, Edward Hughes, and Andrew Gordon Wilson. Epiplexity guided data selection and generation for out-of-distribution generalization. In Advances in Neural Information Processing Systems (NeurIPS 2026), 2026. doi:10.48550/arXiv.2608.11746. To appear. Preprint arXiv:2608.11746.

