## Supplemental Text for "Epiplexity for shrinkage and variable selection in clinical prediction models: a simulation and empirical study"


#### Supplementary methods

This supplement provides details to permit readers to check or repeat the analyses carried out in this study. The main text describes the methods, presents the main results and interprets them, and can be read on its own. The supplement adds details of coding and computation, derivations, simulation settings, further results, sensitivity analyses and the sources of the datasets. The table below shows where to find each topic.

| Section | Title | What it adds to the main text |
| --- | --- | --- |
| S1 | Coding survival outcomes | How event times and censored follow-up enter the code length, the baseline hazard, and what happens when a fit fails |
| S2 | Penalty scale and double shrinkage | Derivations and numerical checks behind two choices in the main text: the scale of the ridge penalty, and not shrinking a ridge fit a second time |
| S3 | The epiplexity df and $E_{\text{shrink}}$ | How the degrees of freedom are estimated from the learning curve, the pilot, a check with variable selection, and results in the core scenarios |
| S4 | First simulation study | The additional scenarios (Table S1) and their results, computation, and the effect of constant predictions on the calibration slopes (Table S2) |
| S5 | Second simulation study | Correlation structure, missing values, preprocessing, the pilot, the order of selection, the imputation method, and what the saved output cannot show |
| S6 | Empirical studies | The six datasets and their sources (Table S3), sampling, models that did not converge, the negative control and the post hoc analysis |

We denote a group of patients as a *batch* and a group of predictors as a *block*. At each step of the learning curve, predictions are made for the next batch before the model is fitted to include it. For regression models fitted to convergence, as here, the estimated epiplexity is the regret of predictive minimum description length. The penalty is chosen to minimise the total prequential code length. When adding a further block of predictors is considered, the cost of choosing that block and the penalty is counted as well.

#### S1 Coding survival outcomes

*Model.* Given predictors $x$, the hazard for a patient during interval $j$, $(c_{j-1}, c_j]$, is $h(t \mid x) = \exp(\alpha_j + x^\top \beta)$. Follow-up starts at $c_0 = 0$, with no upper limit on the final interval. A patient experiencing an event at time $t$ contributes $-\log f(t \mid x)$ to the loss, with $f$ the density of the event time. A patient censored at $t$ contributes $-\log S(t \mid x)$, with $S$ the survival function. Provided censoring is independent of event time, conditional on the predictors, the terms involving the distribution of censoring times cancel out when models are compared on the same patients.

Each patient’s contribution to the Cox partial likelihood depends on the other patients in the risk set, so new patients cannot be scored one at a time. We therefore used the full piecewise-exponential likelihood, which corresponds to Poisson regression when follow-up is divided up at the cut points.[1] The local approximation of Section S2 can then be applied to the coefficients of this regression. For survival data our only numerical check of the theory was how closely the estimated degrees of freedom (df) for a maximum likelihood fit agreed with the number of predictors.

*Cut points.* These were chosen separately for each fit, from the event times in its training sample only. If there were ten or more events, we took the four quintiles of the event times. Otherwise we divided the number of events by two, rounded down, and took at least one interval. Duplicate cut points were counted once. The first fit on the learning curve follows the same rule.

*Baseline hazard.* A small early batch might contain no events. We wished to keep the estimated hazard positive, and so used a gamma prior equivalent to half an event in each interval. If there were $d$ events during $T$ units of follow-up, the prior for $\exp(\alpha_j)$ was centred on the pooled rate $d/T$, or on $0.5/T$ if $d = 0$. All procedures that re-estimated the baseline in this way used the same prior. There was no penalty on the regression coefficients unless the method of fitting called for one.

*First batch.* For a binary outcome we assign probability 0.5 to each possible outcome before the first fit. Each of the first $n_0$ patients then contributes $\log 2$ nats to the code length $L$. For survival outcomes we start scoring after the first batch. All methods use those first patients for fitting and incur the same initial charge within an outcome type.

*Learners fitted by partial likelihood.* For Cox models, maximum likelihood estimation always used the full likelihood, and so did $E_{\text{ridge}}$ if there were 100 predictors or fewer. With more than 100, $E_{\text{ridge}}$ was fitted by partial likelihood using glmnet[2] and Efron’s method for ties.[3] Hence in the Cox scenarios of the second simulation, $E_{\text{block}}$ used one or the other likelihood according to the number of predictor columns under consideration. An estimated block did not necessarily have exactly 50 predictors.

The same partial likelihood procedure was used for $E_{\text{LASSO}}$ and for cross-validated ridge, LASSO and elastic net, whatever the number of predictors. The cross-validated group LASSO was fitted by partial likelihood using grpreg.[4] After fitting by partial likelihood, we held the coefficients fixed and estimated a piecewise-exponential baseline with the linear predictor as an offset. This baseline was used for both coding and validation.

*Failed fits along the penalty path.* If glmnet returned an error, for example because an early batch had only one outcome class or no events, we used the intercept only, or the baseline hazard only. If the sequence of penalties ended early, the fit at the last penalty reached was used for all remaining smaller penalties. The saved results do not show every occasion on which an intercept-only fit was substituted.

*Evidence ridge for survival.* Evidence ridge was fitted with mgcv[5] as a Poisson model on split follow-up time, with cut points from the whole development sample and no gamma prior on the baseline.

#### S2 Penalty scale and double shrinkage

An appropriate ridge penalty for data from 50 patients might well be excessive for data from 500. This depends on whether the prior precision or the penalty per patient is held fixed as patients are added. We investigate this using a local approximation, and ask how much further shrinkage, if any, is warranted after a penalised fit.

We profile out the intercept, and write the slopes in coordinates for which the Fisher information per patient is the identity. Let $u_k$ be the true value of the coefficient in direction $k$, and $\kappa_k$ the corresponding information before rescaling. Let $R(\hat{u})$ be the expected log-loss for new patients, with minimum $R^*$. Then approximately, the estimate from a fit to $m$ patients is

$$\hat{u}_k = s_k (u_k + \varepsilon_k/\sqrt{m}), \qquad \varepsilon_k \sim N(0,1), \qquad \text{(S1)}$$

for some $s_k \in [0,1]$, the proportion of the unpenalised estimate kept in direction $k$. All of it is kept under maximum likelihood ($s_k = 1$). For ridge, with a fixed penalty $\lambda$ per patient as implemented in glmnet, $s_k = \kappa_k/(\kappa_k + \lambda)$, whatever the sample size. With a fixed prior precision $\tau$, $s_k = m\kappa_k/(m\kappa_k + \tau)$, which tends to 1 as more patients are added. Let $a_k = mu_k^2$ be the signal-to-noise ratio. To second order, the expected excess log-loss for new patients is

$$\mathrm{E}\, R(\hat{u}) - R^* = \frac{1}{2m} \sum_k \left[ s_k^2 + a_k (1 - s_k)^2 \right]. \qquad \text{(S2)}$$

The two terms in brackets are respectively the sampling variability of the fitted coefficient and the loss from shrinking a true effect towards zero. The expectation on the left is over all possible development samples.

*Penalty scale.* The optimal ridge precision in any one direction is known.[6] We find its consequence for prequential tuning in the local model, and verify it by simulation. From (S2), if there is an effect in one direction, the least expected excess loss will be achieved if $s = a/(a + 1)$. In terms of the precision this means $m\kappa/(m\kappa + \tau) = mu^2/(mu^2 + 1)$, so the optimal value is $\tau^* = \kappa/u^2$, independent of the sample size $m$. That is, each batch of patients would give least expected excess loss with the same precision as would be optimal for the full sample.

On the other hand, with a fixed penalty per patient, $s$ would be unchanged as $m$ increased. A fit to $m_b$ patients would be used to predict about $m_b$ further patients, each with expected excess loss $[s^2 + m_b u^2 (1 - s)^2]/(2m_b)$. So $B$ such batches, with $\sum_b m_b \approx n$, would give total excess loss approximately proportional to $Bs^2 + a_n(1 - s)^2$, where $a_n = nu^2$. The minimum is at $s = a_n/(a_n + B)$, giving about $B$ times as much weight to the variance as in the full sample. If there are several directions with different optimal precisions, the argument for a common penalty is only approximate.

To compare the two scales, we generated 100 samples of 500 patients. For each, we made predictions in five successive batches, for ten randomly chosen orders of the patients. At the final fit, both scales used the same 8 candidate precisions, doubling from 0.5 to 64. As a standard of comparison, we chose the penalty minimising loss relative to the true risks in the validation set. $E_{\text{ridge}}$ chose a median precision of 8, as did this benchmark, and the corresponding median slopes in validation were 1.02 and 1.01. Holding the penalty per patient constant, the median equivalent precision was 32 and the median slope 1.39.

*Double shrinkage.* We next derive, again in the local model, the amount of further shrinkage to be applied, and verify the result by simulation. Suppose all fitted coefficients except the intercept are multiplied by $c$, and the intercept re-estimated. Let $Q = m \parallel \hat{u} \parallel^2$ be the squared length of the fitted slopes, measured on the information scale. In the original coordinates $Q = m\hat{\beta}^{\top} I \hat{\beta}$, where $I$ is the information per patient, after profiling out the intercept. Thus $Q$ is a Wald-type statistic, based on the coefficients estimated by the learner itself. The expected loss (S2) for $c\,\hat{u}$ is minimised when the factor is

$$s^* = \frac{\sum_k a_k \, s_k}{\sum_k s_k^2 \, (a_k + 1)} = 1 - \frac{d^*}{\mathrm{E}\,Q},$$

$$d^* = \sum_k s_k^2 - \sum_k a_k \, s_k (1 - s_k), \qquad \text{(S3)}$$

where $\mathrm{E}\,Q = \sum_k s_k^2 \, (a_k + 1)$. We assume that at least one direction is retained, so that the denominator is positive. Under maximum likelihood with a fixed set of predictors, $d^*$ would be the number of slopes, and $Q$ would be equal, to second order, to the likelihood-ratio statistic $\chi^2$. Substituting the observed value of $\chi^2$ for $\mathrm{E}\,Q$ gives the commonly used heuristic factor.[7] On the other hand, if the ridge penalty has been optimally chosen in each direction, $s_k = a_k/(a_k + 1)$, so that $d^* = 0$ and $s^* = 1$, and no further shrinkage is needed.

With partial shrinkage, however, $Q$ will not in general equal $\chi^2$. Both the heuristic and $E_{\mathrm{shrink}}$ use twice the improvement in unpenalised log-likelihood compared with the intercept-only model. Expanding to second order about the unpenalised estimate $\overline{u} = u + \varepsilon/\sqrt{m}$ gives

$$\chi^2 = m\left(\parallel \overline{u} \parallel^2 - \parallel \hat{u} - \overline{u} \parallel^2\right) = m \sum_k s_k (2 - s_k)\, \overline{u}_k^2,$$

$$\mathrm{E}\,\chi^2 = \sum_k s_k \, (2 - s_k)(a_k + 1) \; \geq \; \mathrm{E}\,Q, \qquad \text{(S4)}$$

with equality on average only if all $s_k$ take the values 0 or 1. If the $s_k$ were all fixed, the rate of increase of expected regret with $\log m$ under sequential refitting would be $1/2 \sum_k s_k^2$, and so $\mathrm{df}_E$ would equal $\sum_k s_k^2$. To compare the two factors, define $s_E^{\circ} = 1 - \mathrm{df}_E/\mathrm{E}\,\chi^2$. Note that this is defined in terms of the expected likelihood-ratio statistic and so need not be the mean of the estimated factors. Then

$$s^* - s_E^\circ = \frac{\sum_k a_k s_k(1 - s_k) - 2(1 - s_E^\circ)\sum_k s_k (1 - s_k)(a_k + 1)}{\mathrm{E}\,Q}. \qquad \text{(S5)}$$

Provided $\mathrm{df}_E$ is positive, $s_E^\circ$ is less than 1. It would thus always cause some shrinkage, even if the penalty originally applied was excessive and $s^*$ greater than 1. When the signal is strong in the partly shrunk directions ($a_k \gg 1$), the leading term in the numerator is $(2s_E^\circ - 1)\sum_k a_k s_k(1 - s_k)$, and so in this approximation any factor greater than 0.5 may over-shrink. At the other extreme, if there is no signal, $s^* = 0$, while $s_E^\circ$ will be positive if any direction is partly shrunk, and so will under-shrink.

With maximum likelihood and a fixed set of predictors, $Q = \chi^2$ to second order and so $s_E^\circ = s^*$ in the local model, although the value estimated for any particular development sample may depart substantially from this. In the main comparisons we applied $E_{\mathrm{shrink}}$ only following maximum likelihood, and not in conjunction with a tuned ridge penalty.

*Proof.* For each direction, $\mathrm{E}(\hat{u}_k - u_k)^2 = s_k^2/m + (1 - s_k)^2 u_k^2$, and half the sum over directions gives (S2). The expected excess loss when $c\,\hat{u}$ is used will be $1/2\,\mathrm{E} \parallel c\hat{u} - u \parallel^2$, minimised when $c = \mathrm{E}\langle \hat{u}, u\rangle/\mathrm{E} \parallel \hat{u} \parallel^2$. Now $\mathrm{E}\langle \hat{u}, u\rangle = \sum_k s_k u_k^2$ and $\mathrm{E} \parallel \hat{u} \parallel^2 = \sum_k s_k^2 (u_k^2 + 1/m)$, so multiplying each by $m$ gives (S3). Profiling out the intercept, the log-likelihood for the development sample is, to second order, $\ell(v) \approx \ell(\overline{u}) - m/2 \parallel v - \overline{u} \parallel^2$, and so $\chi^2 = 2\{\ell(\hat{u}) - \ell(0)\} = m(\parallel \overline{u} \parallel^2 - \parallel \hat{u} - \overline{u} \parallel^2)$. Since $\hat{u}_k = s_k \overline{u}_k$ and $\mathrm{E}\,m\overline{u}_k^2 = a_k + 1$, (S4) follows. The special cases and (S5) are obtained by substitution, using $\mathrm{E}\,\chi^2 - \mathrm{E}\,Q = 2\sum_k s_k (1 - s_k)(a_k + 1)$.

*Numerical checks.* We generated 4000 patients and 10 predictors, with effects decreasing in magnitude. For penalties of 0, 0.01 and 0.05 per patient, the predicted values of the additional factor were 0.98, 1.07 and 1.41. In validation, the means of the optimal factors were 0.99, 1.07 and 1.37, while all the estimates from the learning curves were close to 0.99. For this separate check, df was estimated from a regression of excess loss per batch on the reciprocal of the training sample size.

For 40 samples from this population, the mean values of the likelihood-ratio statistic with ridge penalties of 0.01, 0.05 and 0.2 were less than under maximum likelihood by 4, 53 and 242 respectively, compared with expected values, from Equation (S4), of 4, 56 and 243. Had $Q$ been used in place of $\chi^2$, the corresponding predicted reductions would have been 93, 310 and 521.

*Batch correction.* Since one fit is used to predict all patients in a batch, we derived an adjustment. Suppose that the expected excess loss per new patient is $c/m$ following a fit to $m$ patients, and that each batch boundary is $r$ times the previous one. Then the same fit is used to predict $(r - 1)m$

further patients, that is, those from $m$ up to $rm$. The total expected excess loss for this batch is $(r-1)m \cdot c/m = (r-1)c$. The increase in epiplexity per unit increase of $\log m$ would therefore be $(r-1)c/\log r$ if the model is refitted only at batch boundaries, rather than $c$ if it is refitted after every patient. If $r = 2$, df estimated from the slope of $S$ against $\log m$ without this correction would be too large by a factor of $1/\log 2 \approx 1.44$. In the numerical check with 3200 patients, the ratio of uncorrected to corrected estimates was 1.443.

#### S3 The epiplexity df and $E_{\text{shrink}}$

*Estimator.* For regular models estimated by maximum likelihood, regret can be expected to increase linearly with $\log m$, with a slope depending on the number of parameters to be estimated.[8] We therefore used the slope to estimate df. At each batch boundary, $S(m)$ was calculated as the total code length for the first $m$ patients less the loss of the maximum likelihood model fitted to them. The values of $S(m)$ were averaged over all random orderings, and a straight line in $\log m$ was fitted by least squares to the averages at the last 3 boundaries, or fewer if there were not 3. Twice the estimated slope was taken as the df, after subtracting the same quantity for a model with an intercept (or baseline hazard) only, averaged over the same random orderings. Since the size of the training set is doubled at each boundary, this difference in df was multiplied by $\log 2$ (Section S2), although this will be only an approximation if the final batch is not the same size as the preceding training set.

From the corrected value of $\text{df}_E$ we calculated $s_E = \max\{0, (\chi^2 - \text{df}_E)/\chi^2\}$. If the estimate of $\text{df}_E$ was negative, the factor would exceed 1, and this was allowed. All estimated slopes were multiplied by $s_E$, and the intercept (or baseline hazard) was re-estimated conditional on these.

*Pilot comparison.* In each of 4 scenarios we simulated 100 datasets and compared 2 estimators of df: the slope as corrected above, and an estimate using only the last batch. The benchmark was $\chi^2(1 - s_{\text{best}})$, where $s_{\text{best}}$ is the best uniform factor, that is, the calibration slope for the maximum likelihood estimates evaluated in the validation sample. Over the 4 scenarios, the mean error of the corrected slope relative to this benchmark was $+16\%$, $-11\%$, $+13\%$ and $-19\%$, and of the estimate using the last batch only, $-23\%$, $-9\%$, $-14\%$ and $-24\%$. Neither was accurate to within $\pm 10\%$ in all 4 scenarios, hence we have used $E_{\text{shrink}}$ purely as a diagnostic. However, both versions and the uncorrected slope were carried forward to the first simulation study.

*Selection.* Would the learning curve allow for the effect of selecting from a number of candidate variables? In a separate check we selected 4 from 20 variables by their univariable association with the outcome, and estimated their coefficients by maximum likelihood, using 100 samples of 500 and 100 of 2000 patients. There were 20 random orderings for each learning curve. With bootstrapping, the 20 variables were screened again in each of 100 bootstrap samples. With 500 patients, the best uniform factor corresponded to 9.2 df, that is, between the 4 variables selected and the 20 considered. The learning curve gave a somewhat higher value (11.9 df, after correction). $E_{\text{shrink}}$ thus allowed for the screening procedure, but overestimated its cost.

For each sample we obtained the difference between the estimated and optimal values of the factor. The absolute bias is the mean difference over all samples, without its sign. The root mean squared error (RMSE) also allows for variation between samples. For samples of 500, the absolute bias was least for the bootstrap (0.023), but the RMSE was slightly smaller (0.164) using the heuristic based on the 4 retained predictors than for the bootstrap (0.172). The paired difference in mean squared error was $-0.0026$ (Monte Carlo standard error, MCSE, 0.0035), less than 2 MCSEs.

| Shrinkage factor | 500 patients | | 2000 patients | |
| --- | --- | --- | --- | --- |
| | **Absolute bias** | **RMSE** | **Absolute bias** | **RMSE** |
| Heuristic, 4 retained predictors | 0.066 | 0.164 | 0.001 | 0.076 |
| Heuristic, 20 candidates | 0.248 | 0.332 | 0.085 | 0.122 |
| Epiplexity factor $s_E$ | 0.090 | 0.212 | 0.025 | 0.085 |
| Bootstrap with selection | 0.023 | 0.172 | 0.013 | 0.081 |

*Results in the core scenarios.* With 3 events per candidate predictor (EPV), the RMSE of the shrinkage factor was 0.57 using $E_{\text{shrink}}$, 0.23 using the heuristic, and 0.16 using the bootstrap. On average, the shrinkage factor using $E_{\text{shrink}}$ was about 0.50 too low. In 3390 of 6000 samples (56.5%) it was exactly 0, implying all predictor coefficients equal to 0. This is to be expected if estimated epiplexity increases so rapidly with log n that the estimated df are greater than the likelihood-ratio statistic. With 20 EPV, the RMSE was 0.078 for $E_{\text{shrink}}$, 0.078 for the heuristic and 0.075 for the bootstrap.

#### S4 First simulation study

We drew 500 development samples for each of the 48 core scenarios and 250 for each additional scenario (Table S1). In the four core scenarios with ten predictors and equal effects, we also applied the fitted models to a second validation sample with a narrower case mix. For logistic models, the coefficients and intercept were fixed once for each scenario, using a reference sample of 200,000 patients. All methods were then applied to the same 100,000 validation patients in each scenario. To assess instability, we followed the predicted risks of the first 500 patients in the validation sample across development samples.

**Table S1.** Variations and controls in the first simulation. Unless specified otherwise, each variation changes one feature of the core design with ten predictors, equal effects and five or ten events per candidate predictor (EPV).

| **Variation** | **Change** |
| --- | --- |
| **Rare outcome** | mean risk 0.05, $n$ computed from that risk |
| **Balanced outcome** | mean risk 0.5 |
| **Weak signal** | true concordance 0.7 |
| **Misspecification** | true linear predictor adds $0.5(x_1^2 - 1) + 0.5x_1x_2$, which the fitted models omit |
| **Selection** | 20 candidates, sparse effects, backward elimination at Wald $P > 0.157$ for maximum likelihood, heuristic shrinkage (df 20), bootstrap shrinkage (elimination repeated) and $E_{\text{shrink}}$ |
| **Narrow case mix** | core fits with 10 predictors and equal effects at all four EPV levels, validated on predictors scaled by 0.7 |
| **Cox model** | Weibull baseline (shape 1.5, rate 0.1), SD of the true linear predictor 1, random censoring 30% or 60%, $n = \lceil \text{EPV} \cdot p/(1 - \text{censoring}) \rceil$ (four scenarios) |
| **Null control** | 10 predictors, no effects, 250 patients |
| **Noise control** | 5 equal true effects and 15 predictors without effect, concordance 0.8, EPV 5 |
| **Large-sample control** | 10 predictors, equal effects, EPV 50 |

For survival outcomes, we observed the event time of every patient in the validation sample. We estimated the calibration slope by fitting a Cox model with the linear predictor as the sole covariate. At the median validation event time $t^*$, we computed the root mean squared difference between predicted and true survival, the ratio of true to predicted mean risk, and the Brier score. The integrated Brier score was approximated by the mean of the scores at ten equally spaced times in $(0, t^*]$.[9] No weighting for censoring was needed.

Within each replicate we fitted all methods to the same development sample. In scenario $k$, replicate $r$ used seed $20261109 + 10^5k + r$. The MCSE of a mean was the standard deviation over replicates divided by the square root of their number. For comparisons between methods, we calculated the MCSE from the paired differences in the same way.[10] If $\hat{p}$ was a proportion over $N$ replicates, its MCSE was $\sqrt{\hat{p}(1 - \hat{p})/N}$. The MCSE of the RMSE of a shrinkage factor was the standard error of its mean squared error divided by twice the RMSE (delta method). For instability, the development samples were resampled 200 times, retaining all 500 patients’ predictions from each sample together.

We used Apple’s vecLib BLAS for the linear algebra, with one thread per worker. The results were within $10^{-13}$ of those obtained with the reference BLAS in 16 replicates of one scenario. In 13 scenarios the Newton step had to be halved in the logistic fit, to prevent divergence of calibration in the large. Over their 542,500 rows of output, this resulted in changes of up to 0.004 to 47 calibration slopes and up to 0.003 to 12 bootstrap factors. For the remaining 52 scenarios, spot checks were within $2 \times 10^{-5}$ of the corresponding values with step halving, and within $4 \times 10^{-7}$ except for one variant of $E_{\text{shrink}}$. Firth’s correction was computed by the brglm2 package[11] in the simulations, and by logistf[12] in the empirical study, because brglm2 diverged for some samples from IST. Both find the maximum of the same penalised likelihood, and give answers agreeing to within $10^{-6}$ where both converge. The range of penalties tried for $E_{\text{LASSO}}$ followed the rule in Section S6, and none of the chosen values was greater than $10^{30}$.

If two methods gave identical predictions, we recorded a paired difference of zero. We left comparisons with missing differences unclassified. In the null scenario all patients had the same true risk, so we did not compare calibration slopes.

When deciding how many replicates to use, we assumed that the standard deviation of the calibration slope would be at most about 0.3. The MCSE of the mean slope would then be at most 0.013 with 500 replicates and 0.019 with 250. At three and five EPV, however, a few models gave nearly identical risks for all patients and the slopes could be extreme. The standard deviation of the slope in a single scenario was then as high as about 210 for $E_{\text{ridge}}$, 200 for ridge tuned by AIC and 22,800 for evidence ridge. We have therefore also given the median slope and the proportion between 0.9 and 1.1.

If the linear predictor is constant, the calibration slope is undefined. The logistic regression routine nevertheless returned a finite value for some of these fits. At three EPV, $s_E$ was zero for 3390 of 6000 development samples (56.5%), all of which had a numerical value of the slope. None of the 6000 fits using $E_{\text{ridge}}$ was constant.

In a post hoc analysis of the 48 core logistic scenarios, we recalculated the slope summaries using the rule from the second simulation. Fits were excluded if the standard deviation of the linear predictor in validation was less than $10^{-10}$. For a paired comparison, both slopes therefore had to be estimable. Constant predictions were retained in every comparison of loss. Existing fits were used throughout. We did not extend this to the other scenarios or to the empirical study.

At three EPV, the smallest of the 12 median slopes increased marginally, from 0.82 to 0.83 for heuristic shrinkage and from 1.10 to 1.11 for cross-validated ridge. For elastic net, the mean proportion of slopes between 0.9 and 1.1 increased from 31.49% to 31.69%. At five EPV, the largest median slope for $E_{\text{LASSO}}$ increased from 0.99 to 1.00. The entries concerned are in Table 3 of the main paper.

Table S2 shows the four rows of Table 4 in which the counts based on the mean paired difference changed. There were no changes in the counts based on the median. For the latter 200 bootstrap samples were used, and where the eligible pairs were unchanged the original standard error was kept. Requiring both slopes to be estimable may favour procedures that often predict a constant value.

**Table S2.** Effect of excluding constant predictions on the mean absolute deviation of the calibration slope from 1. Each triplet counts the scenarios in which $E_{\text{ridge}}$ had a smaller deviation than the comparator, the difference was within two MCSEs of zero, or $E_{\text{ridge}}$ had a larger deviation, in that order. Each row covers 48 scenarios.

| **Comparator** | **Original analysis** | **Estimable pairs only** |
|---|:---:|:---:|
| **Heuristic shrinkage** | 21 / 19 / 8 | 21 / 20 / 7 |
| **Ridge, cross-validation** | 44 / 3 / 1 | 44 / 4 / 0 |
| **Elastic net, cross-validation** | 26 / 10 / 12 | 27 / 10 / 11 |
| **LASSO, code length** | 9 / 14 / 25 | 9 / 15 / 24 |

*Results of the variations and controls.* Losses are per 1000 patients. Backward selection made the greatest difference to the comparison with maximum likelihood. In the remaining variations, $E_{\text{ridge}}$ generally gave lower loss than maximum likelihood, Firth’s correction and uniform shrinkage wherever we fitted them. Differences among ridge methods were usually small.

*Rare outcome, balanced outcome and weak signal.* Excess loss was less for $E_{\text{ridge}}$ than for maximum likelihood, Firth’s method, heuristic and bootstrap shrinkage, LASSO and elastic net, in each of the 6 scenarios. If events were rare or effects small there was no detectable difference from other forms of ridge. If events and non-events were equally frequent, loss for $E_{\text{ridge}}$ was less than for ridge determined by AIC and evidence ridge, and not detectably different from cross-validation. Median slopes were 0.98–1.04.

*Misspecification.* With a squared term and an interaction omitted, all forms of ridge showed some over-shrinkage, with median slopes 1.08–1.13 for $E_{\text{ridge}}$, 1.16–1.20 for cross-validation and 1.02–

1.04 for evidence ridge. Loss was less for $E_{\text{ridge}}$ than for maximum likelihood, Firth’s method, heuristic and bootstrap shrinkage, LASSO and elastic net, with no difference detectable from cross-validated or AIC ridge or from evidence ridge.

*Selection.* With 6 true predictors out of 20, at EPV 5 excess loss was 2.9 per 1000 less using all 20 predictors with $E_{\text{ridge}}$ than with maximum likelihood and stepwise backward elimination ($P > 0.157$). Subsequent application of heuristic or bootstrap shrinkage reduced this to within 2 MCSEs. At EPV 10, backward elimination was better than $E_{\text{ridge}}$, by 0.7 per 1000, and 1.3–1.4 if followed by heuristic or bootstrap shrinkage. LASSO, elastic net and $E_{\text{LASSO}}$ all gave less loss than $E_{\text{ridge}}$, by 1.3–2.3 per 1000, at both EPVs. This was increased to 2.7–3.9 per 1000 for the analogous control with 5 true predictors out of 20.

*Cox model.* $E_{\text{ridge}}$ gave a lower integrated Brier score than maximum likelihood, heuristic and bootstrap shrinkage, LASSO, elastic net and $E_{\text{LASSO}}$ in all 4 scenarios, and also compared with cross-validated ridge, by 0.09–0.17 per 1000, in the 2 scenarios with EPV 10. Median slopes were 1.01–1.06. Considering the probability of survival to the median event time, $E_{\text{ridge}}$ gave the least root mean squared error in 3 scenarios, with cross-validated ridge least in the remaining scenario.

*Narrow case mix at validation.* When risk factors varied less among validation patients than among development patients, $E_{\text{ridge}}$ gave the lowest excess loss of all fitted methods at EPV 10 and 20. With EPV 3 and 5 it was least, except that there was no difference from cross-validated ridge. The single best shrinkage factor applied to maximum likelihood was slightly better than $E_{\text{ridge}}$ at EPV 10 and 20, by 0.15 and 0.16 per 1000.

*Controls.* With no true effects, all differences between predicted risks are spurious, so any deviation from the true common value must increase the expected loss. $E_{\text{ridge}}$ increased the loss by 3.1 per 1000, comparable to cross-validated and evidence ridge. The increase was 3.6 with heuristic shrinkage, 8.5 with bootstrap shrinkage and 25.2 with maximum likelihood. With $E_{\text{LASSO}}$ it was 3.3, not detectably different from $E_{\text{ridge}}$, and with LASSO (3.8) and elastic net (3.7) it was detectably higher, although all three can leave out every predictor. The LASSO with one standard error had a lower loss (1.9). With EPV 50 most methods had losses within 0.15 per 1000 of one another, and median slopes of 0.97–1.03. The exceptions were LASSO with one standard error (1.49) and $E_{\text{ridge}}$ with the penalty per patient (1.24), both still over-shrinking.

*Failed fits.* Cross-validated ridge, both forms of LASSO and the elastic net each gave no solution in 2 out of 1500 samples with 5 predictors and EPV 3 (one set of decreasing effects, one sparse), because in glmnet one outcome group contained fewer than 2 patients. Refitting to obtain the baseline after applying $E_{\text{shrink}}$ failed for 4% of samples for both Cox scenarios with 60% censoring.

#### S5 Second simulation study

*Correlation and signal.* All 50 predictors within each block had unit variance, and were generated with one common underlying factor. The largest eigenvalue of the correlation matrix was about 45 for each of the two blocks of highly correlated noise and 25.5 for each block containing signal. The first few principal components therefore tended to follow predictors unrelated to the outcome. It was of interest to see if selection by code length could tell these blocks from those containing signal.

*Missing values.* In the scenarios with missing values, one of the 20 blocks was fully observed. Within the remaining 19 blocks, each value was missing with constant probability $q$, or with probability $2q\Phi(z)$, where $z$ was the patient’s standardised mean over the fully observed block, and $\Phi$ the distribution function of the standard normal distribution. So each value in these blocks would be missing with probability $q$ on average. For $q = 0.5$, approximately 47.5% of all values would be missing. Missing values for validation patients were generated in the same way.

*Preprocessing.* All steps of preprocessing were derived from the development sample only and then fixed for application to the independent validation sample. All folds of the internal cross-validation used the same imputation, standardisation and division into blocks, derived from the whole development sample. Values were imputed using the median of the predictor in the development sample, or by low-rank imputation. In the latter case, after initial imputation with the column means, we repeated 20 times a truncated singular value decomposition, retaining 10 components.[13] For a new patient, we estimated 10 component scores by least squares on the observed values, penalised with a ridge parameter of $10^{-3}$, and imputed the missing values from these scores. Standardised columns were grouped into $p/50$ blocks by k-means clustering,[14] with 10 starts. If values were imputed by the median, the proportion of each patient’s values missing in a block was appended to that block as an additional predictor.[15]

$E_{\text{block}}$ *settings.* The number of patients in the initial batch was $\max\{20, \lceil n/8 \rceil\}$ when there were 1000 or 5000 candidates. All sets of blocks $A$ were assessed with the same seed and $K = 5$ orderings of the patients, to obtain $L(A)$. The precisions tried for $E_{\text{ridge}}$ were 25 values from $10^{-1}$ to $10^5$ if $A$ comprised more than 100 predictors, and from $10^{-2}$ to $10^4$ otherwise.

*Pilot.* For each type of signal, 50 samples of 250 patients were generated, with 1000 candidate predictors. The mean paired difference in excess log-loss per patient of $E_{\text{block}}$ relative to group

LASSO was $-0.049$ nats (MCSE 0.005) if the signal was sparse and $-0.088$ (MCSE 0.004) if it was spread, in favour of $E_{\text{block}}$. Our criterion was a reduction of at least 2 MCSEs for one type of signal, with no increase for the other, which $E_{\text{block}}$ satisfied. Group LASSO gave little improvement over fitting an intercept only in this pilot.

*Block selection.* Any true block containing one or more non-zero coefficients for its original predictors was counted as selected, so indicators of missing data were ignored. Other methods of ranking blocks were truncated to include the same number of estimated blocks as $E_{\text{block}}$. As the order of patients, and the size of the first batch, could differ for the final ridge fit, these results would be affected to some extent by factors other than ranking.

For 250 patients and 1000 candidates, with no missing values, $E_{\text{block}}$ returned constant predictions in 43 out of 200 samples with sparse signal and 11 out of 200 with spread signal. Such fits were excluded from comparisons of slopes, using the threshold of Section S4. In some cases it was impossible to tell if an empty model had been selected, or if there had been a numerical failure.

*Order of selection.* We investigated the consequences of changing the order in which blocks were selected, but again allowing the same total number to be selected. There was no detectable advantage to selecting blocks by code length, compared with selecting those most strongly associated with the outcome in univariable analysis. In 10 of 12 core scenarios there was no detectable difference. In the other 2, $E_{\text{block}}$ had higher excess loss, by 0.6 and 1.5 per 1000. Selecting blocks at random, or in order of variance, increased excess loss by 33–116 per 1000 relative to $E_{\text{block}}$, for 250 and 500 patients. However, the order of patients also differed between $E_{\text{block}}$ and these alternatives, so the differences are not due to the order of selection alone.

*Imputation method.* All values shown are excess log-losses of $E_{\text{block}}$ per 1000 patients. With no missing data and sparse signal, the mean was 72. With 50% of values missing, it ranged from 71 to 95 using low-rank imputation, and from 93 to 117 using medians. The equivalent figures for spread signal were 39, 44 to 72, and 75 to 102. In each range the largest figure is for missingness that depended on observed values. So low-rank imputation gave the lower loss in all 12 scenarios with missing data, although we have not directly compared these 2 methods of imputation. For 50% missing values, imputing by the median, $E_{\text{block}}$ selected no blocks at all in up to 52% of samples.

*Limits of the saved output.* Only the purity of the clusters and the number of blocks were retained. We do not have the adjusted Rand index, which blocks were selected, or the amounts by which each block contributed to the training loss and to the estimated epiplexity. Nor do we have a complete record of the software versions used for the full run.

*Measures.* For the Cox scenarios, the calibration slope was obtained from a Cox regression of the uncensored validation times on the linear predictor. The Brier score at the median time to event among validation patients, and its integral up to that time, were calculated as in Section S4. All validation patients were uncensored, so application of the usual weights for censored observations[9] would make no difference to these values. Harrell’s concordance[16] was calculated using all times to event in validation. In the absence of censoring this is equal to Uno’s concordance[17] over the same follow-up period. If both were cut off at the median time to event, the comparison would omit the later events.

#### S6 Empirical studies

There were six datasets in the empirical study, five at patient level and one at the level of clinical trials. They are summarised in Table S3, which also links to the original publications. Details of size, outcome, number of candidate predictors and held-out units are given in Table 2 of the main text.

**Table S3.** Datasets used in the empirical study, with the original publications and where we obtained the data.

| Dataset | Observations and setting | Original publication | Obtained from |
| --- | --- | --- | --- |
| GUSTO-I | Patients with acute myocardial infarction treated with thrombolysis in an international trial, 1990–1993 | The GUSTO Investigators, 1993[18] | R package predtools |
| IST | Patients with suspected acute ischaemic stroke in a trial of aspirin and heparin, 36 countries, 1991–1996 | International Stroke Trial Collaborative Group, 1997[19], Sandercock et al., 2011[20] | Edinburgh DataShare |
| UCI Heart | Patients referred for coronary angiography at four centres, 1980s | Detrano et al., 1989[21] | UCI Machine Learning Repository |
| Rotterdam and GBSG | Women with primary breast cancer, from a tumour bank (Rotterdam, 1978–1993) and a trial in node-positive disease (GBSG, 1984–1989) | Foekens et al., 2000[22], Schumacher et al., 1994[23], Royston and Altman, 2013[24] | R package survival |
| NWTS | Children with Wilms tumour in two consecutive North American trials, 1979–1994 | Green et al., 1998[25], Breslow and Chatterjee, 1999[26] | R package survival |
| TrialBench | Phase 1–4 clinical trials registered on ClinicalTrials.gov that posted results with mortality information | Chen et al., 2025[27] | Zenodo |

For all 115 feasible combinations of dataset, held-out unit and EPV level, 100 development samples were drawn. All resulting models were validated both on the unused observations from the units in which the development sample had been drawn, and on the held-out unit. Further details of each dataset, including the unit held out, data source and licence, and how the outcome and predictors were coded, can be found on the relevant data card. All data were obtained from the public sources listed there and are not redistributed by us.

Any constant predictors, and those that were exact linear combinations of others, were removed. Linear dependence was assessed by pivoted QR decomposition with tolerance $10^{-7}$. The number removed was noted. All remaining predictors were standardised, based on the means and standard deviations in the development sample. For survival outcomes, five-year risks and scores were computed at $0.999 \times 5$ years, just before administrative censoring, so that patients censored at five years counted as event-free.

TrialBench was added as the sixth example once the empirical protocol had been frozen. Each registration period was in turn held out for external validation. There was one observation per trial, with the outcome being whether any death was reported. Since the planned number of patients was not available, the number actually enrolled was used, and so results may overstate the accuracy achievable when predicting at registration.

Where maximum likelihood did not converge, the model was refitted with a ridge precision of 0.01, and this was flagged. This occurred in 4156 of 4500 IST samples (92%), 300 of 1500 for TrialBench (20%), 27 of 200 for UCI Heart (13.5%) and 13 of 4200 for GUSTO-I (0.3%). Nearly all IST patients who were unconscious at randomisation had a poor outcome. Any subsequent shrinkage of the coefficients would also be affected.

As a negative control, outcomes were randomly permuted once for each dataset to break their link with the predictors. For survival outcomes, event time and event status were jointly permuted. The analysis was then repeated for just the first eligible validation unit, with EPV 10 or the highest feasible level below that. The standard deviation of the linear predictor was recorded, and the log-loss or Brier score was compared to that from an intercept-only model.

*Results for* $E_{\text{shrink}}$. As for simulation 1, $E_{\text{shrink}}$ shrank too much in small samples. The median slopes of $E_{\text{shrink}}$ on internal validation ranged from 1.26 to 2.07 with 5 EPV, and from 0.97 to 1.05 with 20 EPV.

The largest value in the grid of penalties to be tried for $E_{\text{LASSO}}$ was set equal to the minimum value that would shrink all slopes to zero, calculated using the gradient at zero coefficients. This is checked in a package test against the corresponding value returned by glmnet. For some GUSTO-I samples, glmnet stopped at the first step, returning the placeholder $9.9 \times 10^{35}$. Had we used this as the largest penalty, no penalties in the grid would have been small enough to be useful. The summary procedure therefore stops if any selected penalty exceeds $10^{30}$.

For each held-out unit, the mean paired difference in loss and in $|b - 1|$ was calculated, where $b$ is the calibration slope. The means were then averaged over units with equal weight, provided both the difference and its MCSE could be calculated. The MCSE of this overall mean was the square root of the sum of the squares of the individual MCSEs, divided by the number of units contributing. It thus reflects only variability from one development sample to another, given the available data, and gives no indication of variability between new populations.

With 5 EPV, a few Cox models had almost no variation in predicted risk. As a result, some calibration slopes in external validation reached the hundreds, and dominated the mean paired difference in $|b - 1|$. In a post hoc analysis we therefore also calculated the median paired difference in each unit, and resampled the development samples 200 times to obtain an MCSE. As before, these medians were averaged over units, with the same rule of two MCSEs as in the primary analysis.

### References


1. T. R. Holford. The analysis of rates and of survivorship using log-linear models. *Biometrics*, 36 (2): 299–305, 1980. doi:10.2307/2529982.

2. Jerome Friedman, Trevor Hastie, and Rob Tibshirani. Regularization paths for generalized linear models via coordinate descent. *Journal of Statistical Software*, 33 (1): 1–22, 2010. doi:10.18637/jss.v033.i01.

3. Bradley Efron. The efficiency of Cox’s likelihood function for censored data. *Journal of the American Statistical Association*, 72 (359): 557–565, 1977. doi:10.1080/01621459.1977.10480613.

4. Patrick Breheny and Jian Huang. Group descent algorithms for nonconvex penalized linear and logistic regression models with grouped predictors. *Statistics and Computing*, 25 (2): 173–187, 2015. doi:10.1007/s11222-013-9424-2.

5. Simon N. Wood. Fast stable restricted maximum likelihood and marginal likelihood estimation of semiparametric generalized linear models. *Journal of the Royal Statistical Society: Series B (Statistical Methodology)*, 73 (1): 3–36, 2011. doi:10.1111/j.1467-9868.2010.00749.x.

6. Arthur E. Hoerl and Robert W. Kennard. Ridge regression: biased estimation for nonorthogonal problems. *Technometrics*, 12 (1): 55–67, 1970. doi:10.1080/00401706.1970.10488634.

7. J. C. van Houwelingen and S. le Cessie. Predictive value of statistical models. *Statistics in Medicine*, 9 (11): 1303–1325, 1990. doi:10.1002/sim.4780091109.

8. J. Rissanen. Universal coding, information, prediction, and estimation. *IEEE Transactions on Information Theory*, 30 (4): 629–636, 1984. doi:10.1109/TIT.1984.1056936.

9. E. Graf, C. Schmoor, W. Sauerbrei, and M. Schumacher. Assessment and comparison of prognostic classification schemes for survival data. *Statistics in Medicine*, 18 (17–18): 2529–2545, 1999. doi:10.1002/(SICI)1097-0258(19990915/30)18:17/18<2529::AID-SIM274>3.0.CO;2-5.

10. Tim P. Morris, Ian R. White, and Michael J. Crowther. Using simulation studies to evaluate statistical methods. *Statistics in Medicine*, 38 (11): 2074–2102, 2019. doi:10.1002/sim.8086.

11. Ioannis Kosmidis and David Firth. Jeffreys-prior penalty, finiteness and shrinkage in binomial-response generalized linear models. *Biometrika*, 108 (1): 71–82, 2021. doi:10.1093/biomet/asaa052.

12. Georg Heinze and Michael Schemper. A solution to the problem of separation in logistic regression. *Statistics in Medicine*, 21 (16): 2409–2419, 2002. doi:10.1002/sim.1047.

13. O. Troyanskaya, M. Cantor, G. Sherlock, P. Brown, T. Hastie, R. Tibshirani, D. Botstein, and R. B. Altman. Missing value estimation methods for DNA microarrays. *Bioinformatics*, 17 (6): 520–525, 2001. doi:10.1093/bioinformatics/17.6.520.

14. J. A. Hartigan and M. A. Wong. Algorithm AS 136: a K-means clustering algorithm. *Journal of the Royal Statistical Society: Series C (Applied Statistics)*, 28 (1): 100–108, 1979. doi:10.2307/2346830.

15. Matthew Sperrin, Glen P. Martin, Rose Sisk, and Niels Peek. Missing data should be handled differently for prediction than for description or causal explanation. *Journal of Clinical Epidemiology*, 125: 183–187, 2020. doi:10.1016/j.jclinepi.2020.03.028.

16. F. E. Harrell, Jr., K. L. Lee, and D. B. Mark. Multivariable prognostic models: issues in developing models, evaluating assumptions and adequacy, and measuring and reducing errors. *Statistics in Medicine*, 15 (4): 361–387, 1996. doi:10.1002/(SICI)1097-0258(19960229)15:4<361::AID-SIM168>3.0.CO;2-4.

17. Hajime Uno, Tianxi Cai, Michael J. Pencina, Ralph B. D’Agostino, and L. J. Wei. On the C-statistics for evaluating overall adequacy of risk prediction procedures with censored survival data. *Statistics in Medicine*, 30 (10): 1105–1117, 2011. doi:10.1002/sim.4154.

18. The GUSTO Investigators. An international randomized trial comparing four thrombolytic strategies for acute myocardial infarction. *The New England Journal of Medicine*, 329 (10): 673–682, 1993. doi:10.1056/NEJM199309023291001.

19. International Stroke Trial Collaborative Group. The International Stroke Trial (IST): a randomised trial of aspirin, subcutaneous heparin, both, or neither among 19435 patients with acute ischaemic stroke. International Stroke Trial Collaborative Group. *Lancet*, 349 (9065): 1569–1581, 1997. doi:10.1016/S0140-6736(97)04011-7.

20. Peter A. G. Sandercock, Maciej Niewada, and Anna Członkowska. The International Stroke Trial database. *Trials*, 12: 101, 2011. doi:10.1186/1745-6215-12-101.

21. R. Detrano, A. Janosi, W. Steinbrunn, M. Pfisterer, J. J. Schmid, S. Sandhu, K. H. Guppy, S. Lee, and V. Froelicher. International application of a new probability algorithm for the diagnosis of coronary artery disease. *The American Journal of Cardiology*, 64 (5): 304–310, 1989. doi:10.1016/0002-9149(89)90524-9.

22. J. A. Foekens, H. A. Peters, M. P. Look, H. Portengen, M. Schmitt, M. D. Kramer, N. Brünner, F. Jänicke, M. E. Meijer-van Gelder, S. C. Henzen-Logmans, W. L. van Putten, and J. G. Klijn. The

urokinase system of plasminogen activation and prognosis in 2780 breast cancer patients. *Cancer Research*, 60 (3): 636–643, 2000.

23. M. Schumacher, G. Bastert, H. Bojar, K. Hübner, M. Olschewski, W. Sauerbrei, C. Schmoor, C. Beyerle, R. L. Neumann, and H. F. Rauschecker. Randomized 2 x 2 trial evaluating hormonal treatment and the duration of chemotherapy in node-positive breast cancer patients. German Breast Cancer Study Group. *Journal of Clinical Oncology*, 12 (10): 2086–2093, 1994. doi:10.1200/JCO.1994.12.10.2086.

24. Patrick Royston and Douglas G. Altman. External validation of a Cox prognostic model: principles and methods. *BMC Medical Research Methodology*, 13: 33, 2013. doi:10.1186/1471-2288-13-33.

25. D. M. Green, N. E. Breslow, J. B. Beckwith, J. Z. Finklestein, P. E. Grundy, P. R. Thomas, T. Kim, S. J. Shochat, G. M. Haase, M. L. Ritchey, P. P. Kelalis, and G. J. D’Angio. Comparison between single-dose and divided-dose administration of dactinomycin and doxorubicin for patients with Wilms’ tumor: a report from the National Wilms’ Tumor Study Group. *Journal of Clinical Oncology*, 16 (1): 237–245, 1998. doi:10.1200/JCO.1998.16.1.237.

26. N. E. Breslow and N. Chatterjee. Design and analysis of two-phase studies with binary outcome applied to Wilms tumour prognosis. *Journal of the Royal Statistical Society: Series C (Applied Statistics)*, 48 (4): 457–468, 1999. doi:10.1111/1467-9876.00165.

27. Jintai Chen, Yaojun Hu, Mingchen Cai, Yingzhou Lu, Yue Wang, Xu Cao, Miao Lin, Hongxia Xu, Jian Wu, Xiao Cao, Jimeng Sun, Yuqiang Li, Lucas Glass, Kexin Huang, Marinka Zitnik, and Tianfan Fu. TrialBench: multi-modal AI-ready datasets for clinical trial prediction. *Scientific Data*, 12 (1): 1564, 2025. doi:10.1038/s41597-025-05680-8.
